# The long-term health impact of air pollution exposure on the London Underground

**DOI:** 10.64898/2026.12.01.26369419

**Authors:** Stephan Thies, Calum Kennedy, Jemima Stockton, Alison Sizer, Nicola Shelton, Jonathon Taylor, Adam Dennett, Pia Hardelid, John R Hurst, Matthew Loxham, Laura Horsfall

## Abstract

Metro systems are vital for urban mobility. However, users are often exposed to high levels of fine particulate matter air pollution (PM_2.5_). The long-term health effects of these exposures are poorly understood. We combined route-specific exposure simulations with a large UK cohort to characterise PM_2.5_ exposures on underground and above-ground rail transit and their long-term health impacts. In simulations, we estimated that the average London rail transit user inhaled 35% of their total daily PM_2.5_ dose during transit. Our empirical results suggest that commuting on the London Underground may increase mortality risk relative to commuting via above-ground train. However, we found no evidence of an effect on cancer incidence and no evidence that a hypothetical 30% reduction in PM_2.5_ exposure improved survival. Underground environments may elevate mortality risk, but attributing this to a causal effect of PM_2.5_ exposure is difficult. Improved individual underground PM_2.5_ exposure assessment could improve precision in dose–response analyses.

## Main

Metro systems are vital in modern cities: they move huge volumes of people efficiently, reduce road congestion, and support dense, sustainable urban growth. In 2024, there were 217 metro systems globally, with an annual ridership of 58 billion journeys. The cumulative global network length increased from 10,002 km in 2011 to 20,453 km in 2023^1^. Metro systems also enable policies such as congestion pricing, fare subsidies, or low-emission zones, which can facilitate a switch from car travel to more sustainable transport modes.

However, metro systems also present unique exposures to airborne fine particulate matter (PM_2.5_) which differ markedly from those encountered above ground^2–4^. Mean PM_2.5_ levels on the London Underground (LU) network, which serves approximately 4 million daily journeys, are roughly four times higher than levels at surface background and roadside locations in Central London, despite the fact that more than half of LU stations are above ground^2,5,6^. On some station platforms, concentrations of up to 600 µg*/*m^3^ have been recorded – thirty times higher than surface background levels in London and forty times higher than the World Health Organization (WHO) guideline for average daily PM_2.5_ exposure. Similar PM_2.5_ levels have also been documented in metro systems in many other cities, including New York, Shanghai, and Stockholm^7^.

The composition of PM_2.5_ inside metro systems is also distinctive. Studies have shown that the chemical profile of LU PM_2.5_ is dominated by iron oxide, comprising approximately 47% of the mass, alongside elemental carbon, organic carbon, and a collection of metallic and mineral oxides^2,8,9^. These particles are primarily generated by mechanical abrasion from wheels, rails, and brakes, and are often present as ultrafine and nanoscale aggregates that can potentially enter the bloodstream^8^. While airborne particulate matter is a well-established driver of cardiopulmonary morbidity and mortality, the unique composition of particulate matter on metro systems may confer distinct biological effects. Laboratory and *in vitro* studies indicate that underground PM_2.5_ has a potent capacity to generate reactive oxygen species and is more inflammogenic to airway epithelial cells than typical urban PM_2.5_^10^.

Despite a clear biological basis for potentially detrimental health effects of sustained underground PM_2.5_ exposure, evidence on the long-term health risks within the wider public is limited and sometimes inconsistent^10^. The lack of large-scale population datasets linking commute mode to health outcomes means that existing research is generally limited to occupational cohorts (which may not be representative of the population at large) or short-term exposure studies (which are not informative about long-term impacts). Moreover, due to the difficulty in measuring individual-level PM_2.5_ exposures, analyses typically use coarsened exposure measures – such as ‘job category’ in occupational cohorts – which may be less informative from a policy standpoint.

To address this research gap, we used data from the Office for National Statistics Longitudinal Study (ONS-LS) to link individual commute modes to long-term mortality and cancer incidence. The ONS-LS is a large cohort study comprising decennial UK Census records and life events data (including deaths and cancer registrations) for a representative 1% sample of the usually resident population of England and Wales since 1971. Because it is linked to the UK Census, the ONS-LS contains a rich set of individual-level data – including primary commute mode – which means it provides a unique opportunity to study the long-term health impacts of underground air pollution exposures in a large population cohort. In addition, because the ONS-LS provides information on a participant’s home and work location, it can be used to infer likely commuting routes and therefore to assign individual-level PM_2.5_ exposures.

We first simulated daily PM_2.5_ doses for 10,000 London rail users in 2019 to quantify the contribution of rail travel to total daily inhaled dose. We then used the ONS-LS to estimate counterfactual survival curves for all-cause mortality (1991–2021) and cancer incidence (1991–2015) in a cohort of London rail commuters at the 1991 Census. We constructed counterfactual survival curves for two hypothetical interventions. In the first analysis (the binary exposure analysis), we used a binary indicator for commuting on the LU as our exposure variable, and considered a hypothetical intervention to assign everyone commuting on the LU to instead commute via above-ground rail.

For the second analysis (the continuous exposure analysis), we linked home and workplace locations to a routable rail network to estimate each commuter’s total PM_2.5_ exposure during the commute, and contrasted survival under observed exposures vs. a hypothetical shift intervention to reduce individual PM_2.5_ exposures by 30% for commuters who spent a substantial portion of their commute on the LU. We considered interventions at the 1991 Census only (static) and at each Census in 1991, 2001, and 2011 (sequential). We estimated survival curves using targeted minimum loss-based estimation (TMLE), enabling us to use machine learning to flexibly adjust for a rich set of individual- and area-level confounders while retaining valid statistical inference (Methods).

## Results

### Exposure in transit is a major contributor to total daily PM_2.5_ dose for London rail commuters

We simulated that the average London rail transit user spent around 22 hours per day indoors, 35 minutes at ambient concentrations outdoors, and 76 minutes travelling on the rail network (first row in Figure 1). Average PM_2.5_ levels in transit were much higher than ambient or indoor pollution (second row in Figure 1). The average traveller on the London rail transit network experienced average PM_2.5_ concentrations of about 86 µg*/*m^3^, compared to around 11 µg*/*m^3^ both indoors and outdoors. More than 30% of users experienced average concentrations above 100 µg*/*m^3^, with some travellers experiencing concentrations above 200 µg*/*m^3^. The notable spike in the 10–20 µg*/*m^3^ range was due to individuals riding on above-ground connections, which were assumed to have ambient concentrations.

**Figure 1:**
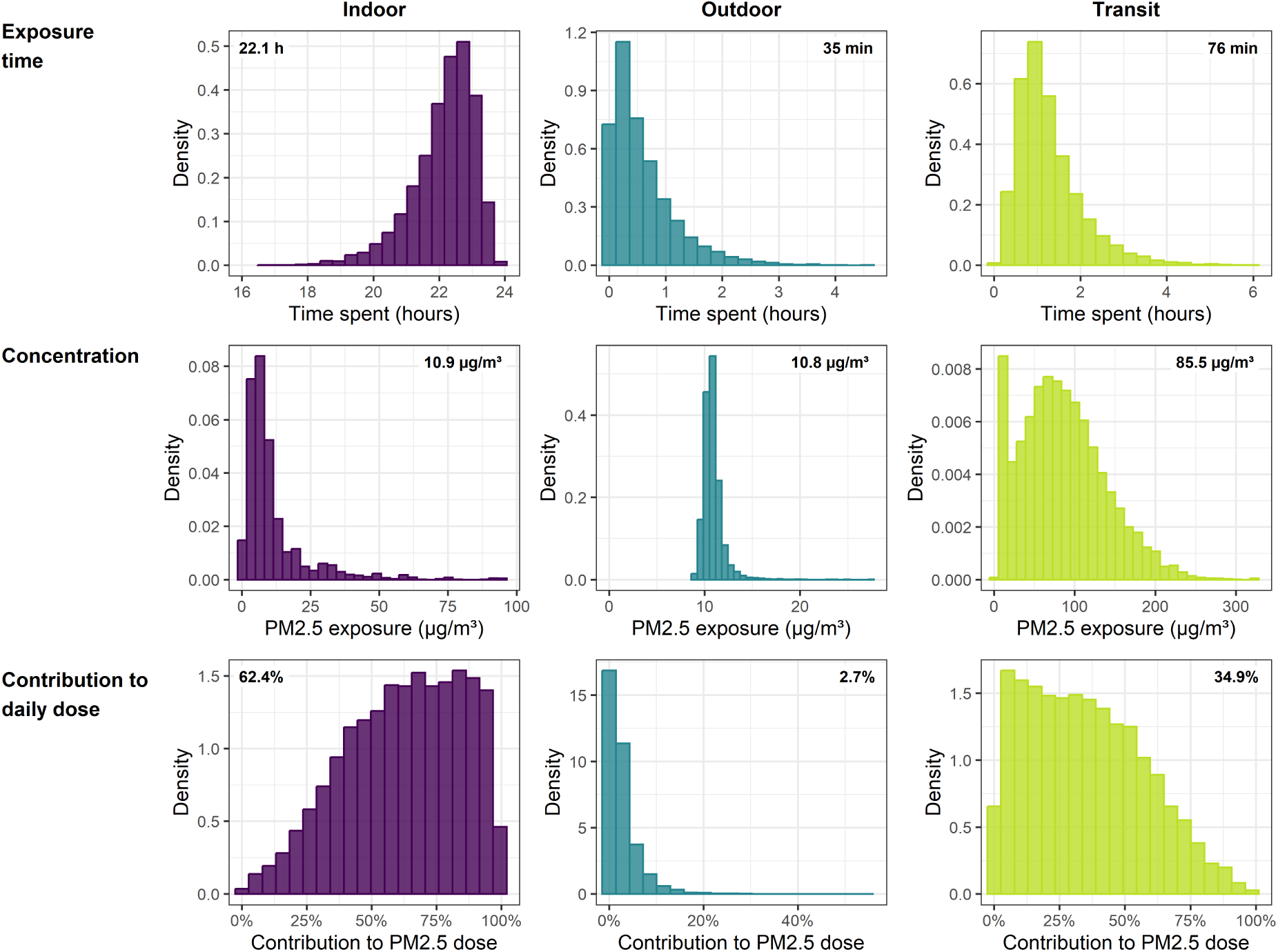
Results of the exposure simulation. The first row shows the distributions of time spent indoors, outdoors, and in transit for each simulated London rail transit user. The second row shows distributions of assumed air pollution concentrations in each environment. The last row shows the implied contributions to the inhaled daily PM_2.5_ dose of each transit user. Bold numbers in the top left or right of each panel indicate the respective mean of the distribution. Data sources: Transport for London (NUMBAT and the London Travel Demand Survey), Smith *et al.*^2^, the 2019 London Atmospheric Emissions Inventory, and Metcalfe & Roth^23^.

We found that, despite spending only 76 minutes in transit, the average London rail transit user inhaled about 35% of their total daily PM_2.5_ dose in transit (final row in Figure 1). This average masked substantial heterogeneity. While some transit users who travelled on short routes or routes that are mostly above ground inhaled less than 10% of their daily dose in transit, pollution on the London rail network contributed more than 50% to the daily dose for the 30% of individuals who travelled most and on the most polluted routes.

Figure 2 shows a map of the inhaled PM_2.5_ dose of the average traveller departing from each station in our study area. Each station’s colour reflects the average dose, while the number of departing travellers is indicated by dot size. Transit users departing from Morden, South Wimbledon, and other stations among the southernmost stops on the Northern line inhaled the highest doses of PM_2.5_ – up to 80 µg. The Northern line has high air pollution concentrations and many travellers departing from its final stops travel for a long time until they transfer or exit the system close to the city centre. Similar to the southern end of the Northern line, travellers departing from the northernmost stops of the Piccadilly, Victoria, and Northern lines also inhaled high doses of PM_2.5_. For comparison, inhaling PM_2.5_ for 24 hours at a concentration of 10 µg*/*m^3^ leads to an inhaled dose of 172 µg (assuming a constant respiration rate of 0.012 m^3^*/*min).

**Figure 2:**
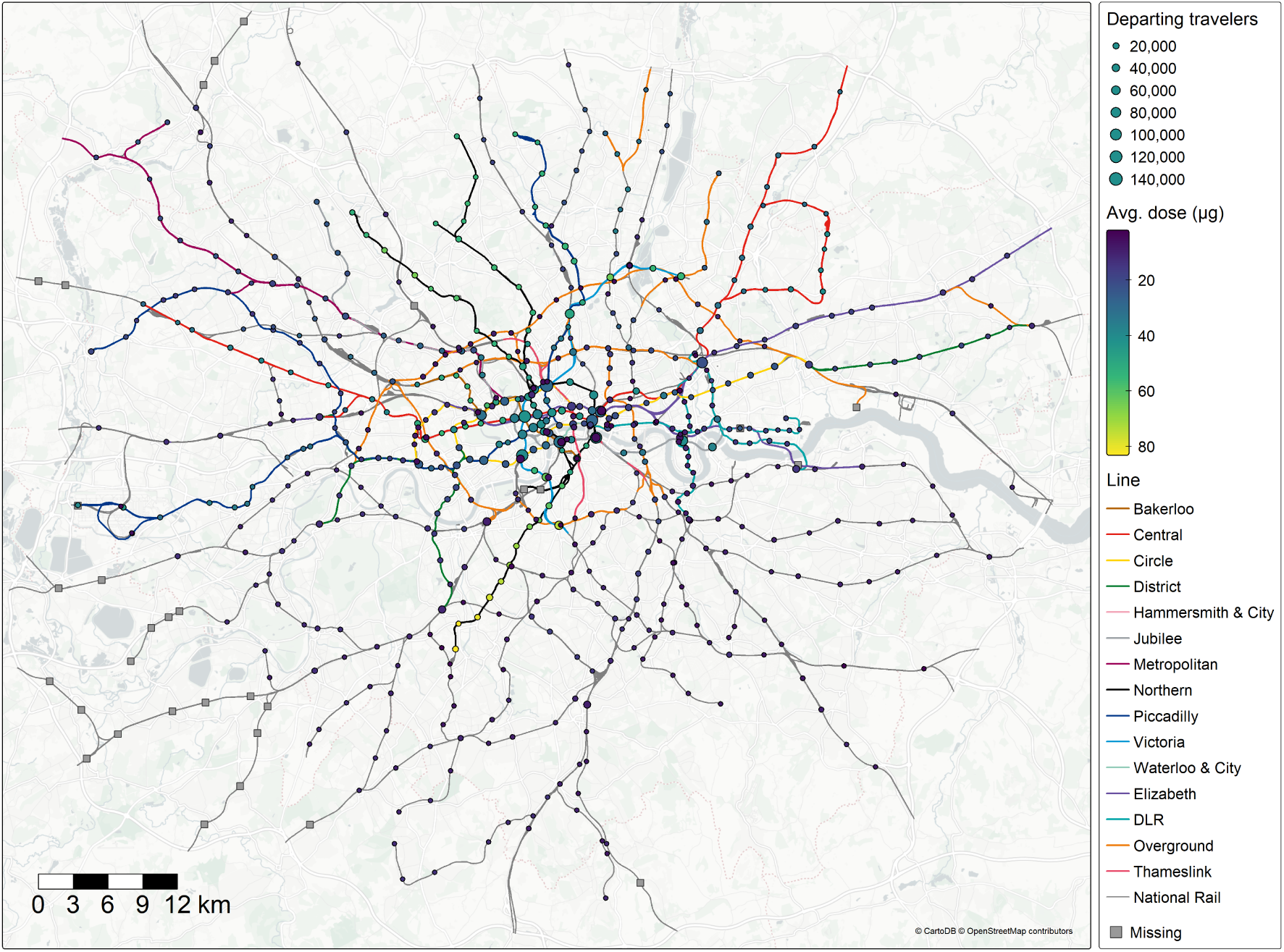
Average PM_2.5_ pollution dose and volume of departing travellers by transit station. For reference, inhaling PM_2.5_ for 24 hours at a concentration of 10 µg*/*m^3^ leads to a daily dose of 172 µg of inhaled PM_2.5_. Data sources: Transport for London (NUMBAT), Smith *et al.*^2^, and the 2019 London Atmospheric Emissions Inventory.

Converting our dose estimates into constant ambient concentration equivalents, the average LU user was exposed to a time-weighted average of roughly 14.9 µg*/*m^3^ throughout the day, compared to 10.8 µg*/*m^3^ for above-ground rail users.

### Commuting on the LU may raise mortality risk, but no evidence of an effect on cancer incidence

In this section, we present results from the binary exposure analysis. LU and train commuters differed systematically in ways that were potentially relevant for long-term health outcomes. LU commuters were less likely to be male and of white ethnicity, were exposed to higher average levels of ambient PM_2.5_, and were more likely to live in more deprived Lower Super Output Areas (LSOAs; measured by Index of Multiple Deprivation (IMD) quintile) (Table 1 and Extended Data Figure 1). These results indicate that unadjusted comparisons between LU and train commuters may be biased due to confounding. The inverse probability weights used in our debiased estimators produced good balance between the two groups, with standardised mean differences for observed confounders generally within 0.05 standard deviations (Extended Data Figure 1). One exception was ambient PM_2.5_ exposure, which remained higher in LU commuters.

**Table 1:** Descriptive statistics by 1991 commute mode.

|  | **Commute mode in 1991** |  |
| **Characteristic** | **Train**<sup>1</sup> | **LU**<sup>1</sup> |
|---|---|---|
| Age (years) | 35 | 35 |
| **Sex** |  |  |
| Female | 1,500 (44%) | 1,984 (48%) |
| Male | 1,875 (56%) | 2,146 (52%) |
| **Ethnicity** |  |  |
| White | 2,934 (87%) | 3,149 (76%) |
| Asian | 143 (4%) | 409 (10%) |
| Black | 215 (6%) | 353 (9%) |
| Mixed | 21 (1%) | 29 (1%) |
| Other | 62 (2%) | 190 (5%) |
| **Tenure** |  |  |
| Owner occupier | 2,727 (81%) | 2,694 (65%) |
| Private rent | 344 (10%) | 772 (19%) |
| Social rent | 279 (8%) | 619 (15%) |
| Other | 25 (1%) | 45 (1%) |
| **Distance to work** |  |  |
| 0–4km | 173 (5%) | 711 (17%) |
| 5–9km | 622 (18%) | 1,530 (37%) |
| 10–19km | 1,872 (55%) | 1,583 (38%) |
| 20–29km | 650 (19%) | 288 (7%) |
| >30km | – | – |
| Other | – | – |
| **Long-term illness** |  |  |
| 0 | 3,296 (98%) | 4,026 (97%) |
| 1 | 79 (2%) | 104 (3%) |
| **Car access** |  |  |
| 0 | 685 (20%) | 1,385 (34%) |
| 1 | 2,690 (80%) | 2,745 (66%) |
| **Economic activity** |  |  |
| Employed — full time | 3,070 (91%) | 3,574 (87%) |
| Employed — part time | 193 (6%) | 322 (8%) |
| Self-employed | 92 (3%) | 185 (4%) |
| Student | 13 (0%) | 31 (1%) |
| Other active | – | – |
| Inactive | – | – |
| **Social class** |  |  |
| Professional | 301 (9%) | 383 (9%) |
| Managerial/technical | 1,275 (38%) | 1,481 (36%) |
| Skilled — non-manual | 1,229 (36%) | 1,415 (34%) |
| Skilled — manual | 313 (9%) | 417 (10%) |
| Partly skilled | 177 (5%) | 316 (8%) |
| Unskilled | 80 (2%) | 118 (3%) |
| **IMD quintile** |  |  |
| 1 | 400 (12%) | 997 (24%) |
| 2 | 767 (23%) | 1,201 (29%) |
| 3 | 719 (21%) | 949 (23%) |
| 4 | 656 (19%) | 626 (15%) |
| 5 | 833 (25%) | 357 (9%) |
| **Marital status** |  |  |
| Single | 1,562 (46%) | 2,134 (52%) |
| Married/civil partnership | 1,593 (47%) | 1,706 (41%) |
| Divorced/separated | 189 (6%) | 228 (6%) |
| Widowed/surviving partner | 31 (1%) | 62 (2%) |
| Estimated ambient PM<sub>2.5</sub> (*µ*g/m<sup>3</sup>) | 10.73 | 11.28 |
| Estimated average TfL PM<sub>2.5</sub> exposure (*µ*g/m<sup>3</sup>) | 38 | 94 |
| Estimated travel time on TfL (seconds) | 2,824 | 2,044 |
| Estimated TfL inhaled PM<sub>2.5</sub> dose (*µ*g) | 22 | 37 |
| Dead at censor | 480 (14%) | 610 (15%) |
| Plausible dead at censor | 375 (11%) | 460 (11%) |
| Cancer at censor | 428 (13%) | 477 (12%) |
| Plausible cancer at censor | 120 (4%) | 146 (4%) |

<sup>1</sup>Mean; n (%). “–” denotes counts suppressed for statistical disclosure control.
*Data source: ONS-LS*

The counterfactual survival curves for all-cause mortality were similar under the static and sequential treatment rules (Figure 3a–d). Under both treatment rules, the counterfactual survival probability for the ‘train’ treatment rule was higher than under the ‘observed’ treatment rule in each time period. Under the static treatment rule, the estimated survival probability difference was 0.47 percentage points (pp; 95% confidence interval [CI] *−*0.004 to 0.94) in 2001, 0.78 pp (95% CI 0.02 to 1.56) in 2011, and 0.22 pp (95% CI *−*0.73 to 1.17) at the end of follow-up in 2021. These point estimates can be interpreted in the following way: under the static rule, we estimated that by 2001 individuals in our cohort were 0.47 pp less likely to have died if, perhaps contrary to fact, they had been assigned to commute on the train in 1991 than if they had been assigned to their actual commute mode.

**Figure 3:**
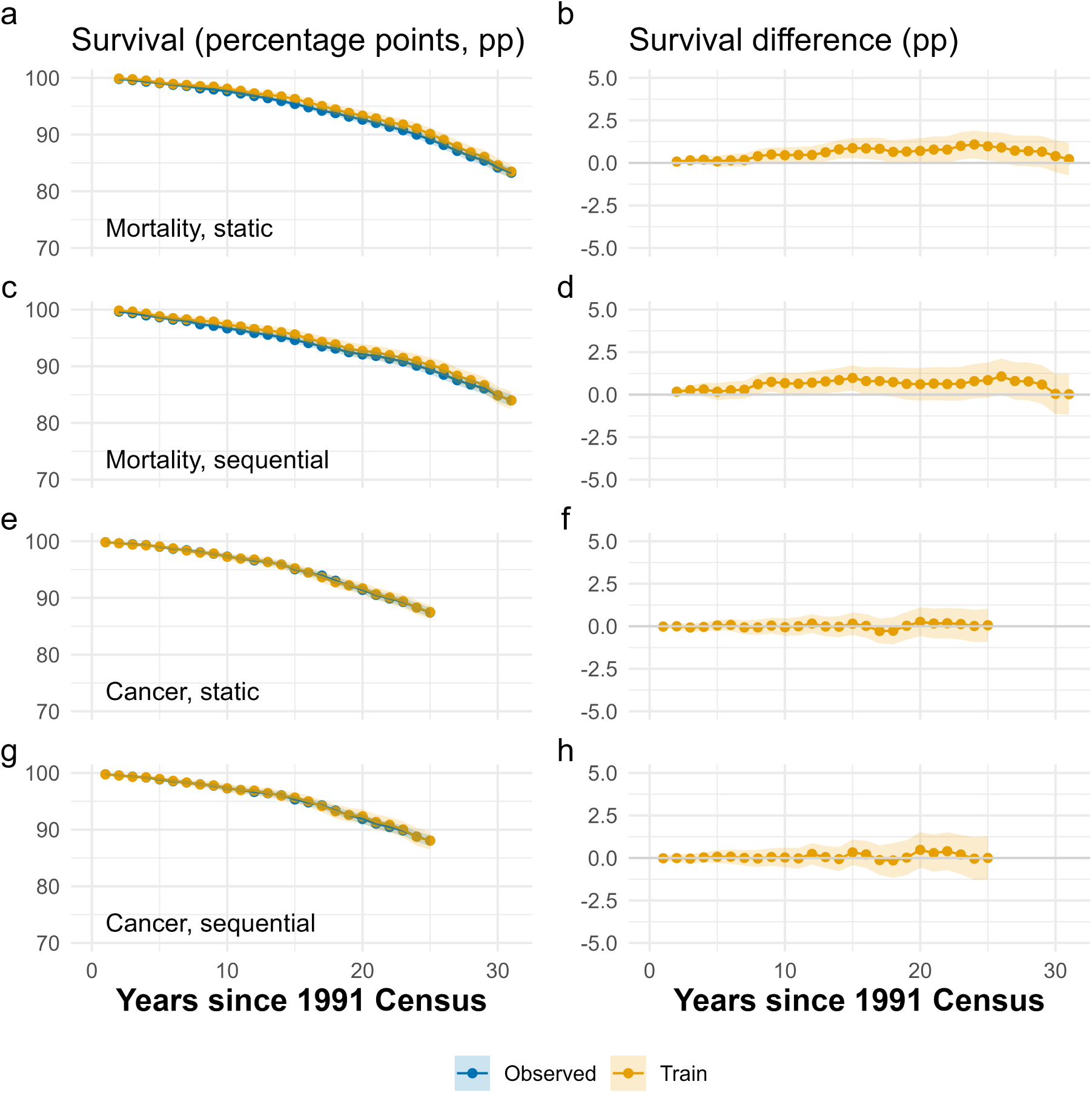
Counterfactual survival curves and survival probability differences for all-cause mortality and cancer incidence under static and sequential versions of the ‘Observed’ treatment rule (blue) and the ‘Train’ treatment rule (orange). The left panel shows the counterfactual survival curves. The right panel shows the estimated survival probability difference under the ‘Train’ treatment rule vs. the ‘Observed’ treatment rule - positive numbers indicate higher survival probability under the ‘Train’ treatment rule. Time is in years of follow-up, with time 1 corresponding to 1991. Follow-up ends in 2021 for mortality and 2015 for cancer. Pointwise 95% confidence intervals are displayed as ribbons. Data source: ONS-LS.

Estimated survival probability differences were of similar magnitude for the sequential treatment rule, though the pointwise confidence intervals were slightly wider. Under the sequential treatment rule, the corresponding survival probability differences were 0.64 pp (95% CI 0.004 to 1.27) in 2001, 0.64 pp (95% CI *−*0.32 to 1.62) in 2011, and 0.03 pp (95% CI *−*1.17 to 1.23) at the end of follow-up. Of those commuting on the LU in 1991 who remained uncensored, only 27% were still commuting on the LU in 2001 and 17% in 2011, so the static rules largely capture differences in commute mode around 1991 rather than sustained exposure over follow-up. The static and sequential survival curves for all cancers were nearly identical under the ‘Observed’ and ‘train’ treatment rules, with pointwise confidence intervals covering zero for every time period (Figure 3e–h).

Our counterfactual survival curves for all-cause mortality were robust to leave-one-out covariate analyses (Extended Data Figure 2). Point estimates from standard IPW and g-formula estimators for all-cause mortality had the same sign as TMLE estimates, though their magnitudes were smaller and confidence intervals generally included zero. Confidence intervals were notably wider for the IPW estimator than for the TMLE estimator. Unweighted survival curves were qualitatively similar to survival curves produced using TMLE (Extended Data Figure 3). A Cox proportional hazards model adjusting for the same covariates gave a hazard ratio for all-cause mortality of 1.03 (95% CI 0.90 to 1.18) for LU vs. train commuters. This result was consistent in direction with the TMLE estimates, though the confidence interval included one (Extended Data Table 1). We report hazard ratios for comparability with existing literature, though we focus primarily on the counterfactual survival probability difference as our estimand of interest.

Restricting outcomes to mortality from causes plausibly related to particulate matter produced slightly smaller point estimates, with confidence intervals that generally covered zero. Differences for plausible cancers were small, with confidence intervals covering zero (Extended Data Figure 4). Survival probability differences for all-cause mortality were larger for men than for women, with no notable sex differences for cancer (Extended Data Figure 5a–d).

### No evidence that reducing PM_2.5_ exposure improved survival among commuters using the LU

In this section, we present results from the continuous exposure analysis, in which a hypothetical shift intervention reduced commute PM_2.5_ exposure by 30%. Potential confounders were broadly similar across TfL inhaled PM_2.5_ dose quintiles (Table 2), with the exception of distance to work and LSOA IMD quintile – individuals with longer commutes and who lived in the most deprived quintile of LSOAs tended to have higher total commute PM_2.5_ exposure. Exposure nonetheless varied widely across the cohort. We estimated that the inhaled commute PM_2.5_ dose was 4.0 µg in the lowest exposure quintile and 73.7 µg in the highest quintile – around 40% of the 24-hour inhaled PM_2.5_ dose at an ambient concentration of 10 µg*/*m^3^.

**Table 2:**
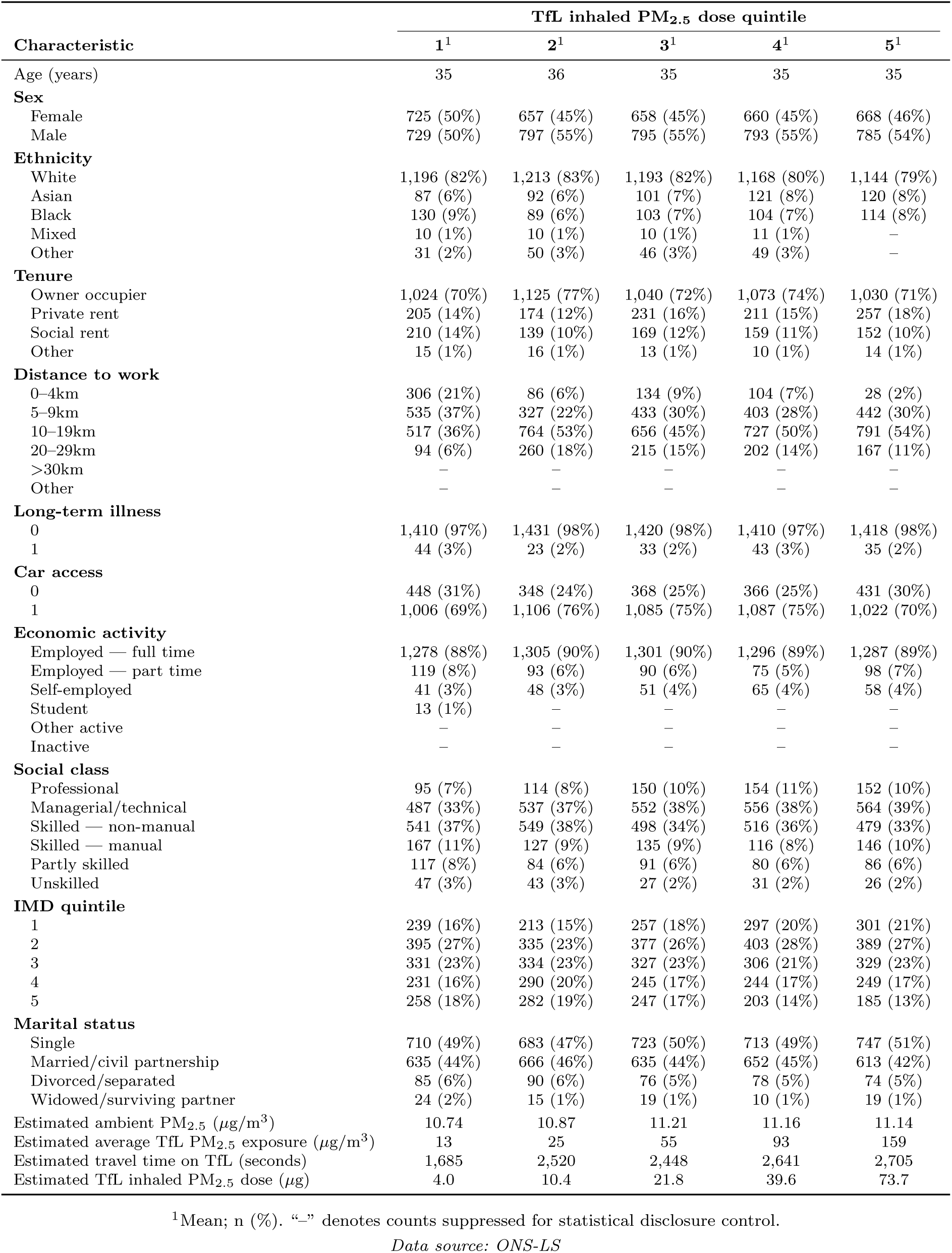
Descriptive statistics — continuous exposure analysis, by TfL inhaled PM_2.5_ dose quintile.

|  | **TfL inhaled PM<sub>2.5</sub> dose quintile** |  |  |  |  |
| **Characteristic** | **1**<sup>1</sup> | **2**<sup>1</sup> | **3**<sup>1</sup> | **4**<sup>1</sup> | **5**<sup>1</sup> |
|---|---|---|---|---|---|
| Age (years) | 35 | 36 | 35 | 35 | 35 |
| **Sex** |  |  |  |  |  |
| Female | 725 (50%) | 657 (45%) | 658 (45%) | 660 (45%) | 668 (46%) |
| Male | 729 (50%) | 797 (55%) | 795 (55%) | 793 (55%) | 785 (54%) |
| **Ethnicity** |  |  |  |  |  |
| White | 1,196 (82%) | 1,213 (83%) | 1,193 (82%) | 1,168 (80%) | 1,144 (79%) |
| Asian | 87 (6%) | 92 (6%) | 101 (7%) | 121 (8%) | 120 (8%) |
| Black | 130 (9%) | 89 (6%) | 103 (7%) | 104 (7%) | 114 (8%) |
| Mixed | 10 (1%) | 10 (1%) | 10 (1%) | 11 (1%) | – |
| Other | 31 (2%) | 50 (3%) | 46 (3%) | 49 (3%) | – |
| **Tenure** |  |  |  |  |  |
| Owner occupier | 1,024 (70%) | 1,125 (77%) | 1,040 (72%) | 1,073 (74%) | 1,030 (71%) |
| Private rent | 205 (14%) | 174 (12%) | 231 (16%) | 211 (15%) | 257 (18%) |
| Social rent | 210 (14%) | 139 (10%) | 169 (12%) | 159 (11%) | 152 (10%) |
| Other | 15 (1%) | 16 (1%) | 13 (1%) | 10 (1%) | 14 (1%) |
| **Distance to work** |  |  |  |  |  |
| 0–4km | 306 (21%) | 86 (6%) | 134 (9%) | 104 (7%) | 28 (2%) |
| 5–9km | 535 (37%) | 327 (22%) | 433 (30%) | 403 (28%) | 442 (30%) |
| 10–19km | 517 (36%) | 764 (53%) | 656 (45%) | 727 (50%) | 791 (54%) |
| 20–29km | 94 (6%) | 260 (18%) | 215 (15%) | 202 (14%) | 167 (11%) |
| >30km | – | – | – | – | – |
| Other | – | – | – | – | – |
| **Long-term illness** |  |  |  |  |  |
| 0 | 1,410 (97%) | 1,431 (98%) | 1,420 (98%) | 1,410 (97%) | 1,418 (98%) |
| 1 | 44 (3%) | 23 (2%) | 33 (2%) | 43 (3%) | 35 (2%) |
| **Car access** |  |  |  |  |  |
| 0 | 448 (31%) | 348 (24%) | 368 (25%) | 366 (25%) | 431 (30%) |
| 1 | 1,006 (69%) | 1,106 (76%) | 1,085 (75%) | 1,087 (75%) | 1,022 (70%) |
| **Economic activity** |  |  |  |  |  |
| Employed — full time | 1,278 (88%) | 1,305 (90%) | 1,301 (90%) | 1,296 (89%) | 1,287 (89%) |
| Employed — part time | 119 (8%) | 93 (6%) | 90 (6%) | 75 (5%) | 98 (7%) |
| Self-employed | 41 (3%) | 48 (3%) | 51 (4%) | 65 (4%) | 58 (4%) |
| Student | 13 (1%) | – | – | – | – |
| Other active | – | – | – | – | – |
| Inactive | – | – | – | – | – |
| **Social class** |  |  |  |  |  |
| Professional | 95 (7%) | 114 (8%) | 150 (10%) | 154 (11%) | 152 (10%) |
| Managerial/technical | 487 (33%) | 537 (37%) | 552 (38%) | 556 (38%) | 564 (39%) |
| Skilled — non-manual | 541 (37%) | 549 (38%) | 498 (34%) | 516 (36%) | 479 (33%) |
| Skilled — manual | 167 (11%) | 127 (9%) | 135 (9%) | 116 (8%) | 146 (10%) |
| Partly skilled | 117 (8%) | 84 (6%) | 91 (6%) | 80 (6%) | 86 (6%) |
| Unskilled | 47 (3%) | 43 (3%) | 27 (2%) | 31 (2%) | 26 (2%) |
| **IMD quintile** |  |  |  |  |  |
| 1 | 239 (16%) | 213 (15%) | 257 (18%) | 297 (20%) | 301 (21%) |
| 2 | 395 (27%) | 335 (23%) | 377 (26%) | 403 (28%) | 389 (27%) |
| 3 | 331 (23%) | 334 (23%) | 327 (23%) | 306 (21%) | 329 (23%) |
| 4 | 231 (16%) | 290 (20%) | 245 (17%) | 244 (17%) | 249 (17%) |
| 5 | 258 (18%) | 282 (19%) | 247 (17%) | 203 (14%) | 185 (13%) |
| **Marital status** |  |  |  |  |  |
| Single | 710 (49%) | 683 (47%) | 723 (50%) | 713 (49%) | 747 (51%) |
| Married/civil partnership | 635 (44%) | 666 (46%) | 635 (44%) | 652 (45%) | 613 (42%) |
| Divorced/separated | 85 (6%) | 90 (6%) | 76 (5%) | 78 (5%) | 74 (5%) |
| Widowed/surviving partner | 24 (2%) | 15 (1%) | 19 (1%) | 10 (1%) | 19 (1%) |
| Estimated ambient PM<sub>2.5</sub> (µg/m<sup>3</sup>) | 10.74 | 10.87 | 11.21 | 11.16 | 11.14 |
| Estimated average TfL PM<sub>2.5</sub> exposure (µg/m<sup>3</sup>) | 13 | 25 | 55 | 93 | 159 |
| Estimated travel time on TfL (seconds) | 1,685 | 2,520 | 2,448 | 2,641 | 2,705 |
| Estimated TfL inhaled PM<sub>2.5</sub> dose (µg) | 4.0 | 10.4 | 21.8 | 39.6 | 73.7 |

<sup>1</sup>Mean; n (%). “–” denotes counts suppressed for statistical disclosure control.
*Data source: ONS-LS*

The counterfactual survival probabilities for all-cause mortality under the static and sequential shift interventions were marginally lower than those under the observed exposure. This is opposite to the expected direction (we would expect that survival probability would be higher under an intervention to reduce PM_2.5_ exposure), though the magnitude of the difference was small. Under the static intervention, the estimated survival probability difference was *−*0.005 pp (95% CI *−*0.19 to 0.18) in 2001, *−*0.18 pp (95% CI *−*0.48 to 0.11) in 2011, and *−*0.37 pp (95% CI *−*0.75 to 0.001) in 2021. Pointwise confidence intervals for the survival probability difference covered zero at most time points under both the static and sequential rules (Figure 4a–d). Counterfactual survival probabilities for cancer were also lower under the shifted vs. the observed exposure, though the point estimates were small. Under the sequential treatment rule, confidence intervals for the survival probability difference excluded zero in later periods, but under the static rule they covered zero (Figure 4e–h).

**Figure 4:**
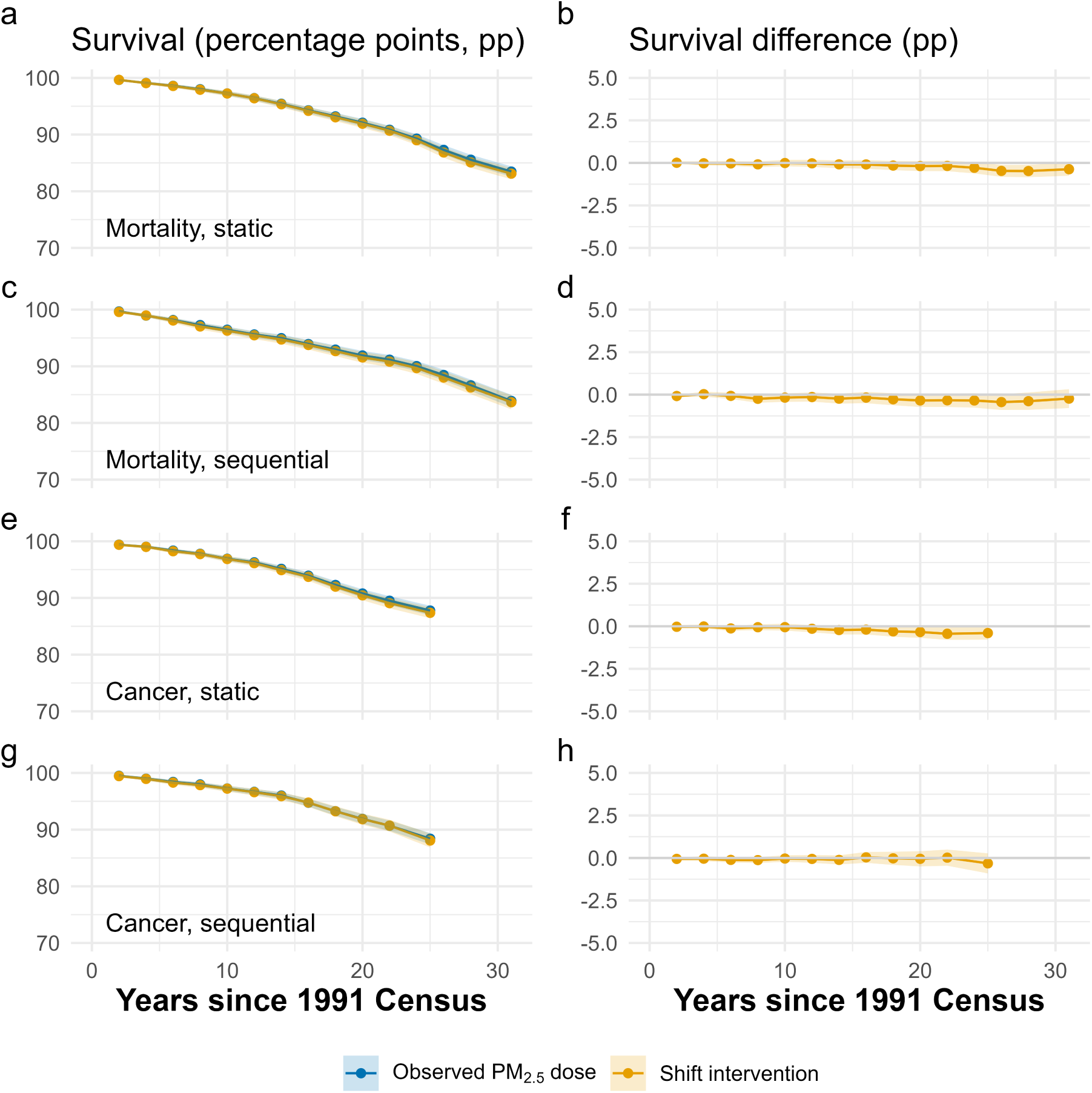
Counterfactual survival curves for all-cause mortality and cancer incidence under static and sequential versions of the ‘Observed PM_2.5_ exposure’ rule (blue) vs. a shift intervention to reduce exposure by 30% (orange). The left panel shows the counterfactual survival curves. The right panel shows the estimated survival probability difference under the shift intervention vs. the ‘Observed’ treatment rule - positive numbers indicate higher survival probability under the shift intervention. Time is in years of follow-up, with time 1 corresponding to 1991. Pointwise 95% confidence intervals are displayed as ribbons. Data source: ONS-LS.

Restricting the analysis to individuals with an estimated walking time to their nearest station of 20 minutes or less, where exposure classification is likely to be most accurate, counterfactual survival probabilities for all-cause mortality and cancer were still lower under the shift intervention but confidence intervals generally covered zero (Extended Data Figure 6a–h). In a Cox proportional hazards model, inhaled commute PM_2.5_ dose was not associated with all-cause mortality (hazard ratio 0.9998 per unit increase, 95% CI 0.997 to 1.002; Extended Data Table 1). Results for plausible mortality and plausible cancer (Extended Data Figure 7), and sex-specific results (Extended Data Figure 5e–h), were similar, with small differences and confidence intervals that generally covered zero.

## Discussion

### Key findings and limitations

We simulated that the average London rail transit user inhaled around 35% of their daily PM_2.5_ dose during transit, despite transit taking up only 5% of their day. Our counterfactual survival curves suggested that commuting on the LU relative to the above-ground train may increase mortality risk. However, we found no evidence of an effect on cancer incidence and no evidence that a 30% reduction in commute PM_2.5_ exposure improved survival among commuters using the LU.

There are several possible explanations for the apparent discrepancy between the results under the two hypothetical interventions. One possible explanation for our results is that, despite the rich socio-demographic covariates available via the ONS-LS, our effect estimates for the binary contrast are biased due to unmeasured confounding. One potentially important confounder is household income, which could impact commute mode (via its effect on location choice) and has been shown to be strongly linked to long-term health^11^. While our propensity score weighting was able to balance various social class indicators between LU and train commuters (Extended Data Figure 1), it is possible that systematic differences remain with respect to household income, which could bias our estimates.

Alternatively, our estimates from the shift intervention could suffer from attenuation bias due to exposure misclassification. Our PM_2.5_ exposure measure was constructed from multiple data sources and relied on several simplifying assumptions. As a result, our exposure estimates could be noisy, leading to attenuation bias. A final potential explanation is that commuting on the LU does negatively affect long-term health, but this effect is mediated via other channels such as noise, overcrowding, heat, or respiratory infections. For example, underground systems expose commuters to high noise levels that, when experienced daily, may contribute to hearing damage, stress, and non-auditory health effects such as elevated cardiovascular risk. A recent study found that noise levels on Underground trains routinely exceed 80 decibels^12^. By comparison, the WHO recommends that long-term average railway noise outside the home should not exceed 54 decibels^13^. If these additional stressors faced by LU commuters are important determinants of future survival outcomes, we would potentially falsely attribute any negative effects of commuting on the LU to the effect of increased PM_2.5_ exposure.

It is worth noting that, even in the absence of other factors, we would expect smaller survival differences under the shift intervention. The estimated average inhaled PM_2.5_ dose for LU commuters was 37 µg compared to 22 µg for train commuters. The binary exposure analysis corresponds to an intervention to reduce the average inhaled dose for LU commuters to the average exposure for train commuters – i.e. a decrease of 15 µg. The shift intervention corresponds to an intervention to reduce commute exposure for commuters using the LU by 30% – or roughly 11 µg. If the health effects of commuting on the LU are mediated by PM_2.5_ and assuming that the dose–response relationship is linear, counterfactual survival differences in the continuous exposure analysis should be smaller than in the binary exposure analysis.

### Comparison to existing literature

The closest research to ours comprises two occupational cohort studies of Transport for London (TfL) workers. Mak *et al.*^14^ studied the relationship between PM_2.5_ exposure and sickness absences within a cohort of around 30,000 TfL employees. Compared with office workers, LU train drivers had higher rates of all-cause sickness absence, but there was insufficient evidence to establish a dose–response relationship for more polluted vs. less polluted lines. Using a fifty-year cohort of around 117,000 TfL workers, Mak *et al.*^15^ found that LU workers had a higher risk of all-cause and cancer-related mortality than office workers. In a population-based study, Patterson *et al.*^16^ used the ONS-LS to examine associations between commute mode and long-term mortality and cancer. However, their analysis did not distinguish between LU and above-ground rail commuters.

Our work extends this literature in two important ways. First, our continuous exposure analysis used individual-level PM_2.5_ exposure estimates, as opposed to binning individuals by coarse measures such as job category. Second, our analysis targeted an explicit causal estimand with minimal assumptions on the underlying data structure. Existing results are typically presented in terms of hazard ratios estimated using a Cox proportional hazards model. Hazard ratios are difficult to interpret causally, especially when the underlying proportional hazards assumption is implausible^17^. By contrast, our analysis centred on a well-defined ‘model-free’ estimand – the counterfactual survival probability difference – and we constructed debiased machine learning estimators for this quantity under an explicit set of causal identifying assumptions.

### Implications and future work

Our findings suggest that LU commuting modestly elevates 30-year mortality risk relative to above-ground rail, though it is difficult to attribute this to a causal effect of PM_2.5_ exposure. However, precautionary mitigation is nonetheless warranted given that *in vitro* studies demonstrate that LU PM_2.5_ has potent reactive oxygen species-generating capacity, appears more inflammogenic than typical urban PM_2.5_, and increases susceptibility to pneumococcal infection in experimental models^10,18^. Airborne magnetic iron oxide nanoparticles generated by subway systems can enter the bloodstream and have been shown to pose pulmonary risks to urban commuters, providing a mechanistic basis for harm that population studies at current precision may be underpowered to detect^8,19^.

Future epidemiological work should address potential exposure misclassification which could attenuate our dose–response results. Wearable PM_2.5_ sensors can capture within-journey variation with sufficient accuracy for population deployment. Linkage of recorded journey history to health measurements or registries would provide exposure trajectories far richer than our decennial Census snapshots^20^. There are several established ways to reduce PM_2.5_ on underground metro systems – for example, platform screen doors have been found to reduce platform concentrations by 10–50% and rolling stock modernisation on a Toronto metro line reduced below-ground PM_2.5_ by one-third^21,22^.

These interventions simultaneously create opportunities to study health effects. Working more closely with public transport providers could yield both improved exposure assessment and near-term health evidence. For example, the LU’s Piccadilly line (one of the most heavily used and most polluted lines) is currently undergoing a £3.4bn upgrade including the introduction of fully air-conditioned rolling stock (https://tfl.gov.uk/corporate/improvements-and-projects/piccadilly-line-upgrade). Linking electronically recorded Oyster/contactless payment card journey histories to repeated spirometry measures in a Piccadilly commuter cohort, before and after full fleet replacement, could provide near-term causal evidence on whether engineering interventions translate to measurable respiratory health gains. Longer-term outcomes remain challenging, but extending our cancer follow-up beyond 2015 and restricting analyses to biologically plausible subtypes, particularly lung cancer, remain priorities given the long latency periods involved.

## Methods

### Data

#### The ONS Longitudinal Study

The ONS-LS is a linked dataset of census and life events data (including deaths and cancer registrations) for a representative 1% sample of the usually resident population of England and Wales. Since the 1971 Census, the ONS-LS has linked records for people born on one of four selected dates in the calendar year. The same dates were used to update the sample at the 1981, 1991, 2001, and 2011 Census waves. Entries to the ONS-LS can occur via birth or immigration, and exits via death, emigration, or loss to follow-up (https://www.ucl.ac.uk/population-health-sciences/epidemiology-health-care/research/ucl-research-department-epidemiology-public-health/research/health-and-social-surveys-research-group/studies/celsius/about-ons-ls).

The ONS-LS contains detailed individual-level socio-demographic information, including age, sex, ethnicity, economic activity, health status, and social class. Importantly, the dataset also contains information on primary commute mode for individuals who are in employment.

We used a subsample of the ONS-LS data derived from the 1991, 2001, and 2011 Census waves. Individuals were included in the subsample if they were aged 16 or over, classified as economically active in at least one of the 1991, 2001, or 2011 Census waves, and lived and worked inside the M25 (the orbital motorway around London) in at least one of the three Census waves. The final dataset contained 498,272 individuals.

#### Transport for London exposure data

We used Transport for London’s (TfL’s) multi-rail demand dataset, NUMBAT, to extract information on all available public transit routes and stations in 2019 (https://crowding.data.tfl.gov.uk). This includes information on all LU, Overground, Tramlink, and National Rail services in Greater London and the wider region that has commuter rail connections into Greater London. It excludes bus services. NUMBAT does not directly provide travel times between consecutive stops on the same line. Therefore, we supplemented NUMBAT with information on travel times between consecutive stops from 2023 schedule data for Greater London from the Traveline National Dataset.

To derive PM_2.5_ exposure on the LU we leveraged the supplementary data from Smith *et al.*^2^, who measured PM_2.5_ concentrations in 89% of LU stations and between stations. Previous analysis of the data suggests that pollution concentrations on the LU are stable over time and indicates that measured pollution levels are accurate after calibration. For a detailed discussion, see Smith *et al.*^2^.

For surface-level stops and for stops where measured pollution concentrations are not available in Smith *et al.*^2^, we used information on annual average ambient PM_2.5_ concentrations from the 2019 London Atmospheric Emissions Inventory. Concentrations are available on a grid with 20 m resolution covering our entire study area. They are modelled based on estimates of local traffic, heating, wood burning, and other sources of pollution. We also leveraged these data in our empirical analysis to control for ambient air pollution exposure at workplace and residence locations.

We also used data on indoor air pollution concentrations from Metcalfe & Roth^23^ to estimate the likely contribution of air pollution exposure on the LU to total daily inhaled doses of PM_2.5_. They conducted a large measurement campaign in the Borough of Camden in 2022 and 2023, recording indoor air pollution concentrations in 258 households. We used distributions of indoor air pollution constructed from their data to simulate daily PM_2.5_ pollution exposure of rail transit users.

#### Construction of PM_2.5_ exposure estimates

First, we assessed the likely overall contribution of PM_2.5_ exposure on the LU to total daily inhaled doses of rail transit users in 2019. We started with this analysis to assess the potential importance of LU PM_2.5_ for public health. In a second step, we constructed proxies for likely historical doses of LU PM_2.5_ on different commute routes. We linked this information to the ONS-LS based on individuals’ commute mode, residence, and workplace location and used it to estimate the effect of reducing commute PM_2.5_ exposure on long-term health outcomes.

#### Daily PM_2.5_ exposure simulation for 2019 rail transit users

To simulate the likely contribution of LU air pollution to the total daily inhaled PM_2.5_ dose of rail transit users, we used NUMBAT to assemble a routable version of London’s rail network incorporating LU, Overground, and National Rail services. For all LU network links we added measured PM_2.5_ concentrations from Smith *et al.*^2^. For links that are above ground or not recorded by Smith *et al.*^2^, we assumed that pollution levels inside the train correspond to ambient PM_2.5_ concentrations. We used our assembled network to compute the overall travel time and average PM_2.5_ pollution exposure on each possible route.

We simulated daily pollution exposures for 10,000 rail transit users (passengers on the LU and London’s other rail services). For each simulated user, we sampled their number of daily trips using data from the London Travel Demand Survey 2019. We sampled their first trip using route-level flows from NUMBAT. We selected their subsequent trips in a chained manner so that each traveller returned to their origin station by the end of the day. We computed the total travel time and inhaled PM_2.5_ dose along all routes while in transit. We sampled time spent outdoors from a Beta distribution and sampled ambient air pollution exposure from the 2019 London Atmospheric Emissions Inventory. We computed time spent indoors as the time remaining after subtracting travel time and time spent outdoors. We sampled indoor pollution concentrations from the distribution of average household-level PM_2.5_ concentrations from Metcalfe & Roth^23^. For further details, see Supplementary Appendix A.

#### PM_2.5_ exposure computations for 1991 commuters

To construct historical doses of LU PM_2.5_ on different commute routes, we relied on the routable 2019 NUMBAT network but dropped all links that were not available in 1991. Since no historical measurements of air pollution inside carriages are available, we continued to use the concentrations measured by Smith *et al.*^2^ for our historical simulation; Supplementary Appendix A discusses whether this is likely to over- or underestimate historical concentrations.

We linked commute PM_2.5_ exposure data to the ONS-LS based on residence and workplace Lower Super Output Area (LSOA) pairs. An LSOA is a geographic unit of the UK Census. Our study area covered all 5,553 LSOAs from the 2011 Census located inside the M25. Each LSOA is made up of an average of five whole Output Areas (OAs), the smallest available geographic unit in the Census.

To connect the LSOA information to the station information, we augmented our transit network with walking links: we first introduced links between each station and the OA in which the station is located. We then connected each OA to all neighbouring OAs and to all OAs within 1 km using the shortest path between OA centroids on the walking network. Based on the resulting network, we computed the shortest path between all OA centroids in London. In a final step, we aggregated the resulting origin–destination travel times and pollution concentrations between OAs up to the LSOA-pair level. This gave us estimates of travel times and likely pollution concentrations between LSOAs when walking and using the rail transit network.

To minimise disclosure risk, average PM_2.5_ exposures and travel times between LSOA origin–destination pairs, as well as ambient above-ground PM_2.5_ by LSOA, were coarsened into integer-valued bins. From the binned data, we calculated individual commute PM_2.5_ exposures in the following way: we found the median value of the individual’s average TfL PM_2.5_ exposure bin, the median value of the individual’s TfL journey time bin (in minutes), and took the product. Then, we converted the cumulative PM_2.5_ exposure into an inhaled dose assuming a constant respiration rate of 0.012 m^3^*/*min. We verified that the coarsening had negligible impacts and that inferred binned pollution doses were strongly correlated with unbinned doses.

#### Constructing the survival curves

We used the ONS-LS to construct a retrospective cohort of individuals commuting to work on the LU or the train in 1991. We analysed this cohort under two exposure definitions. In the binary exposure analysis, the exposure was an indicator for commuting on the LU rather than the train. In the continuous exposure analysis, the exposure was our estimated commute PM_2.5_ exposure.

We used this cohort to construct counterfactual survival curves comparing survival probabilities under different ‘rules’ for assigning treatment. In both analyses, we compared survival under the observed treatment with survival under a hypothetical intervention: switching LU commuters to the train in the binary exposure analysis, and reducing commute PM_2.5_ exposure by 30% for commuters using the LU in the continuous exposure analysis. These rules were based on Longitudinal Modified Treatment Policies (LMTPs), a general framework that nests many familiar classes of intervention. We implemented static and sequential versions of our treatment rules. The static versions used information only from the 1991 Census wave, while our sequential versions used data from across multiple Census waves (where feasible).

#### Construction of the study cohort

The study cohort comprised individuals present at the 1991 Census who were living within the M25 and commuting to work on the LU or the train. We restricted the cohort to people living within the M25 so that everybody in the cohort had (at least theoretically) a non-zero probability of commuting to work via either the LU or the train in 1991, avoiding potential structural positivity violations (see Supplementary Appendices C and D). The cohort contained 7,505 individuals, of whom 4,130 were commuting on the LU in 1991. The continuous exposure analysis included the 7,267 individuals for whom we could estimate commute PM_2.5_ exposure.

In the binary exposure analysis, the treatment variable for our static analyses was a binary indicator for whether an individual was commuting to work on the LU or train in 1991. For our sequential analyses, the treatment variable was commute mode at each Census wave, taking the values ‘LU’, ‘train’, or ‘other’ (any other commute mode, working from home, or not in work). By construction, everyone in the cohort was commuting on the LU or the train in 1991 (see Supplementary Appendix D). In both analyses, the sequential versions also used commute mode recorded at the 2001 and 2011 Censuses, in which the LU category also included light rail and tram (for example, the Docklands Light Railway and Tramlink). Commuters on these modes could not be distinguished from LU commuters at these waves.

In the continuous exposure analysis, the treatment variable was defined as the estimated cumulative PM_2.5_ exposure on the quickest route to work for both LU and train commuters (equivalently, the inhaled commute PM_2.5_ dose, which is proportional to cumulative exposure under our constant respiration rate assumption). In our static analyses this was the exposure in 1991. In our sequential analyses it was the exposure at each Census wave, which we set to zero for individuals who were no longer commuting on the LU or the train (Supplementary Appendix D).

Our primary outcomes were all-cause mortality and incidence of any cancer. As a sensitivity analysis, we also considered survival curves for ‘plausible’ mortality (deaths due to causes plausibly related to particulate matter air pollution exposures) and ‘plausible’ cancer (cancers plausibly related to particulate matter air pollution exposures). Our procedure for defining plausible mortality and plausible cancer is described in Supplementary Appendix B. In our analyses, we treated death as a competing risk for cancer or plausible cancer diagnosis. For ‘plausible mortality’ outcomes, we used an indicator for ‘implausible mortality’ (i.e. death from any International Classification of Diseases, ninth or tenth revision (ICD-9 or ICD-10) category not included in plausible mortality) as a competing risk.

We selected relevant possible confounders which were available and could be coded consistently across all three Census waves (1991, 2001, and 2011). The final set of covariates was age, sex, ethnicity, marital status, economic activity, social class, housing tenure, long-term illness, car access, distance to work, ambient PM_2.5_, and the Index of Multiple Deprivation (IMD) quintile of the residential LSOA. We recoded categorical variables to ensure consistency across Census waves. Further information on the covariates is available in Extended Data Table 2.

#### Censoring

We dealt with censoring due to loss to follow-up differently depending on whether we were considering a static or sequential treatment rule. For static treatment rules, we set the censoring time to the time of the event if the individual had the event by the end of follow-up. If the individual was not observed to have the event by the end of follow-up, we set the censoring time to the last period they were observed in the ONS-LS. Our sequential treatment rules were more demanding because they required us to have non-missing covariate values across all three Census waves. Therefore, we set the censoring time to the time of the event if the individual was observed to have the event and had non-missing covariate information at every Census wave preceding the event. If the individual had missing covariate information or was missing at a Census wave, we set the censoring time to the last period they were observed in the ONS-LS. We give further detail on our censoring approach in Supplementary Appendix B.

#### Causal estimands and treatment rules

Our causal estimands were differences between counterfactual survival curves indexed by different ‘rules’ for assigning treatment. We defined our treatment rules using Longitudinal Modified Treatment Policies (LMTPs)^24^. An intervention is an LMTP if it can be expressed as some function of the ‘natural value of treatment’ (i.e. the value the treatment would have taken absent the intervention) and the covariate history. LMTPs are a general framework nesting many common classes of intervention, including ‘always-treat’ vs. ‘never-treat’ style contrasts and shift interventions (for example, an additive shift where the treatment level is increased or decreased by some fixed amount for all individuals).

In the binary exposure analysis, our treatment rules simulated a hypothetical experiment comparing the observed commute modes with an intervention that switched every LU commuter to the train, leaving train commuters unchanged. Our causal estimands were differences between counterfactual survival probabilities under the ‘train’ and ‘observed’ treatment rules. In the continuous exposure analysis, our treatment rules simulated a hypothetical experiment where each individual’s cumulative PM_2.5_ exposure was reduced by 30% (i.e. a multiplicative shift intervention). We applied the shift only to individuals whose average commute PM_2.5_ concentration exceeded 20 µg*/*m^3^ – that is, individuals likely to spend a substantial part of their commute on the LU – and only when the shifted exposure remained above the 5th percentile of the observed exposure distribution among individuals with the same distance to work, to avoid potential positivity violations (Extended Data Figure 8). A 30% reduction is similar to the reduction in below-ground PM_2.5_ reported following the modernisation of rolling stock on a Toronto metro line^22^.

We implemented static and sequential versions of our treatment rules. Our static treatment rules corresponded to a single time-point intervention on the 1991 treatment (e.g. switching everyone commuting on the LU in 1991 to the train, or reducing eligible commuters’ 1991 PM_2.5_ exposure by 30%). In our sequential treatment rules, we intervened at each Census wave (1991, 2001, and 2011): at each wave, individuals commuting on the LU were switched to the train in the binary exposure analysis, and eligible commuters had their PM_2.5_ exposure reduced by 30% in the continuous exposure analysis. Because these rules act on the commute mode or exposure that an individual would naturally have at each wave, they accommodate individuals who retire, leave London, or change commute mode, and we did not censor individuals who switched commute mode (Supplementary Appendix D). Importantly, our sequential treatment rules did not require us to intervene in non-Census years where we did not have access to treatment or covariate data.

#### Identifying assumptions

To connect our causal estimands to the observed data, we made the sufficient identifying assumptions outlined in Díaz *et al.*^25^. That is, we assumed common support of the treatment intervention, positivity of the censoring mechanism, and strong sequential randomisation of the treatment and censoring mechanisms. Common support and positivity are required to ensure that our interventions are supported in the data. The strong sequential randomisation assumptions are required to identify the effect of an LMTP in a hypothetical experiment with no censoring.

Further details on our causal model, estimands, and identifying assumptions are given in Supplementary Appendix C. Further details on our treatment rules are provided in Supplementary Appendix D.

#### Estimation

For our static treatment rules, we used the ‘lmtp’ R package to implement targeted minimum loss-based estimation (TMLE) of our causal estimands (counterfactual survival probabilities) based on the estimand’s efficient influence curve under the nonparametric model^26^. TMLE belongs to a class of ‘debiased’ estimators which permit the use of generic machine learning algorithms in the estimation procedure whilst retaining valid statistical inference^27^. This means that our approach avoids the strong parametric assumptions inherent to traditional g-formula or inverse probability weighting (IPW) methods.

Because our sequential treatment rules were defined in terms of interventions at decennial Census waves, we constructed an adapted estimator for the sequential case which respects sparsity in the treatment and covariate measurements. In all analyses, we estimated the nuisance functions with a Super Learner and five-fold cross-fitting. For the continuous exposure analysis, we binned outcomes into two-year intervals. For further details on our estimation strategy, see Supplementary Appendix E.

#### Sensitivity analyses

Some causes of death (e.g. accidental death) and some types of cancer are likely unrelated to commute mode. Therefore, we estimated counterfactual survival curves for plausible mortality and plausible cancer (see Supplementary Appendix B and Extended Data Figures 4 and 7). We estimated sex-stratified survival curves for all-cause mortality and all cancers in both analyses (Extended Data Figure 5). We also tested the sensitivity of our results to modelling assumptions. In the binary exposure analysis, we conducted a leave-one-out validation exercise where we re-estimated the counterfactual survival curves using the estimator described above, leaving out one covariate at a time. We generated point estimates and pointwise confidence intervals for the survival probability difference under these alternative specifications. We also compared our results to survival curves generated by standard IPW and g-formula methods, and to unweighted survival curves.

Our cumulative PM_2.5_ exposure estimates were potentially noisy for people who lived far away from their origin station, since we assumed these people walked to their nearest station. This could lead to individuals being wrongly assigned to commutes whose cumulative PM_2.5_ exposure differs greatly from their true exposure. To assess the sensitivity of our results to these potentially noisy outliers, we re-estimated the survival curves for people whose estimated walking time to the nearest station was 20 minutes or less – i.e. people to whom we could assign an origin station with reasonable confidence.

In both analyses, we also estimated Cox proportional hazards models and reported the hazard ratios for the exposure variables. In both analyses, the Cox models included the same covariates as our main LMTP estimators (Extended Data Table 1).

## Data Availability

Transport for London NUMBAT data are available at https://crowding.data.tfl.gov.uk. The Traveline National Dataset is available at https://www.data.gov.uk/dataset/0447f8d9-8f1b-4a68-bbc8-246981d02256/traveline-national-dataset. The latest version of the London Atmospheric Emissions Inventory is available at https://data.london.gov.uk/dataset/london-atmospheric-emissions-inventory-laei-2022-2lg5g.
The ONS-LS dataset is restricted to fully accredited researchers under the Digital Economy Act 2017. Access to the ONS-LS is subject to approval on a project-by-project basis. Researchers seeking to access the ONS-LS should contact the Centre for Longitudinal Study Information & User Support (CeLSIUS) at.

https://github.com/UCL-Wellcome-Trust-Air-Pollution/ONS-LS-health-impacts-air-pollution-on-the-underground

## Data availability

Transport for London NUMBAT data are available at https://crowding.data.tfl.gov.uk. The Traveline National Dataset is available at https://www.data.gov.uk/dataset/0447f8d9-8f1b-4a68-bbc8-246981d02256/traveline-national-dataset. The latest version of the London Atmospheric Emissions Inventory is available at https://data.london.gov.uk/dataset/london-atmospheric-emissions-inventory-laei-2022-2lg5g.

The ONS-LS dataset is restricted to fully accredited researchers under the Digital Economy Act 2017. Access to the ONS-LS is subject to approval on a project-by-project basis. Researchers seeking to access the ONS-LS should contact the Centre for Longitudinal Study Information & User Support (CeLSIUS) at.

## Code availability

All code used in the analysis is available at https://github.com/UCL-Wellcome-Trust-Air-Pollution/ONS-LS-health-impacts-air-pollution-on-the-underground.

## Acknowledgements

This research was funded in whole or in part by the Wellcome Trust [Grant number 225195/Z/22/Z]. For the purpose of open access, the authors have applied a CC by public copyright license to any Author Accepted Manuscript version arising from this submission.

The permission of the Office for National Statistics to use the Longitudinal Study is gratefully acknowledged, as is the help provided by staff of the Centre for Longitudinal Study Information & User Support (CeLSIUS). CeLSIUS is funded by UKRI under project ES/B001046/1. The authors alone are responsible for the interpretation of the data.

This work contains statistical data from ONS which is Crown Copyright. The use of the ONS statistical data in this work does not imply the endorsement of the ONS in relation to the interpretation or analysis of the statistical data. This work uses research datasets which may not exactly reproduce National Statistics aggregates.

Jonathon Taylor is funded by the European Union under the Atmopolis project [101238690]. Views and opinions expressed are however those of the author(s) only and do not necessarily reflect those of the European Union or the European Climate, Infrastructure, and Environment Executive Agency (CINEA). Neither the European Union nor the granting authority can be held responsible for them. Matthew Loxham is supported by a Biotechnology and Biological Sciences Research Council David Phillips Fellowship (BB/V004573/1).

## AI statement

Original manuscript drafting was done by the authors, though Claude was used to assist with editing, formatting, and spellchecking. Most of the code used was written manually by CK inside the ONS secure research environment. However, Claude was used to check for coding errors using synthetic data outside of the ONS secure environment. The code to implement our sequential LMTP estimator was written by Claude based on the structure of the ‘lmtp’ R package and later imported into the ONS secure environment.

## 3 Extended Data

### 3.1 Figures

**Extended Data Figure 1:**
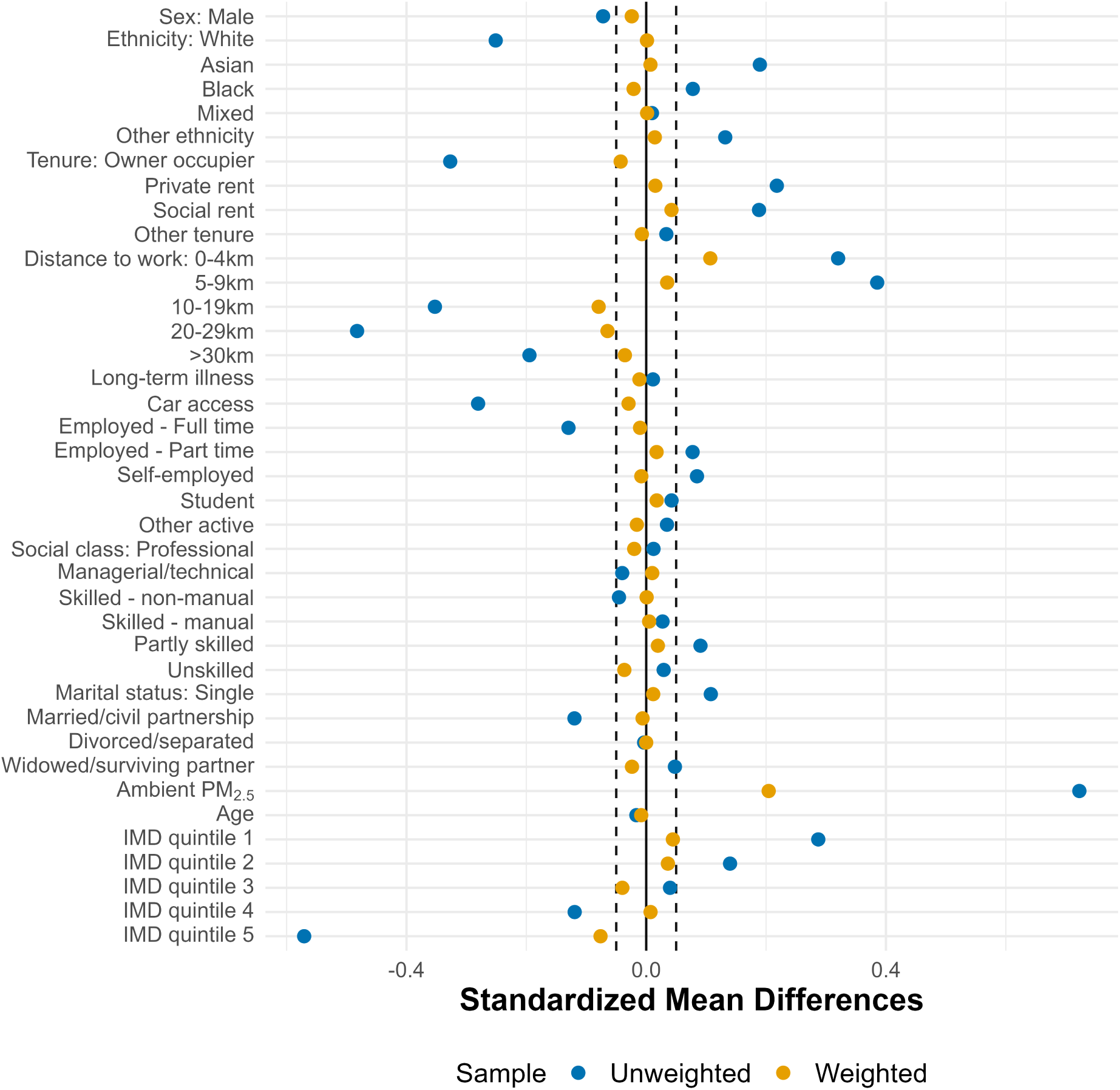
Covariate balance between LU and train commuters for the binary exposure analysis. Each row shows the standardised mean difference in the specified covariate between LU and train commuters. Positive values indicate a larger value for LU commuters – for categorical variables they indicate that a higher share of LU commuters fall into that category than train commuters. Blue dots show standardised mean differences in the unweighted cohort and orange dots show standardised mean differences in the weighted cohort. Dashed lines at *±*0.05 standard deviations. Data source: ONS-LS.

**Extended Data Figure 2:**
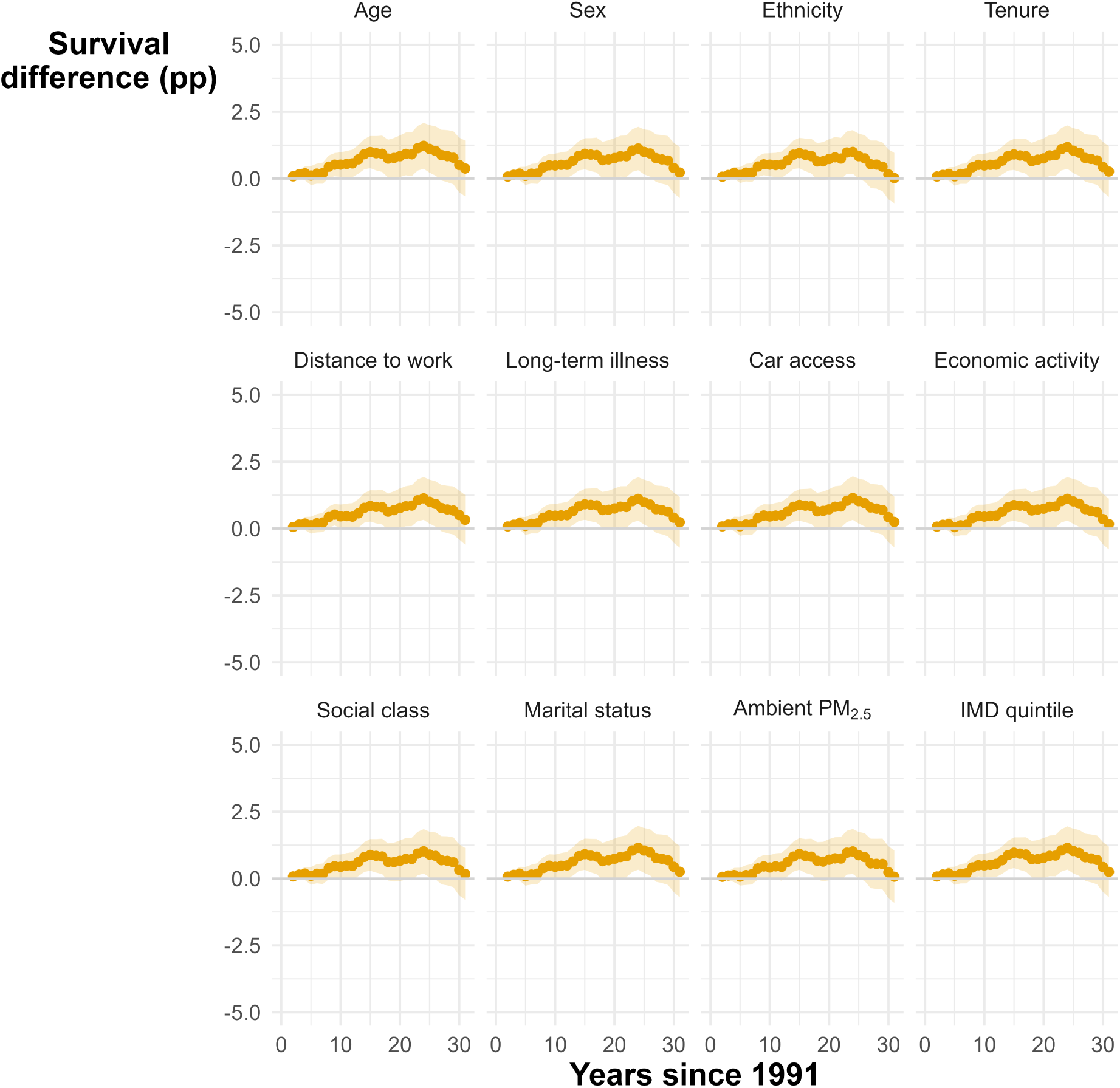
Leave-one-out counterfactual survival probability differences for all-cause mortality – binary exposure analysis. Each plot shows the estimated survival probability differences for the ‘Observed’ vs. ‘Train’ treatment rules with the labelled covariate omitted from the estimation procedure. Data source: ONS-LS.

**Extended Data Figure 3:**
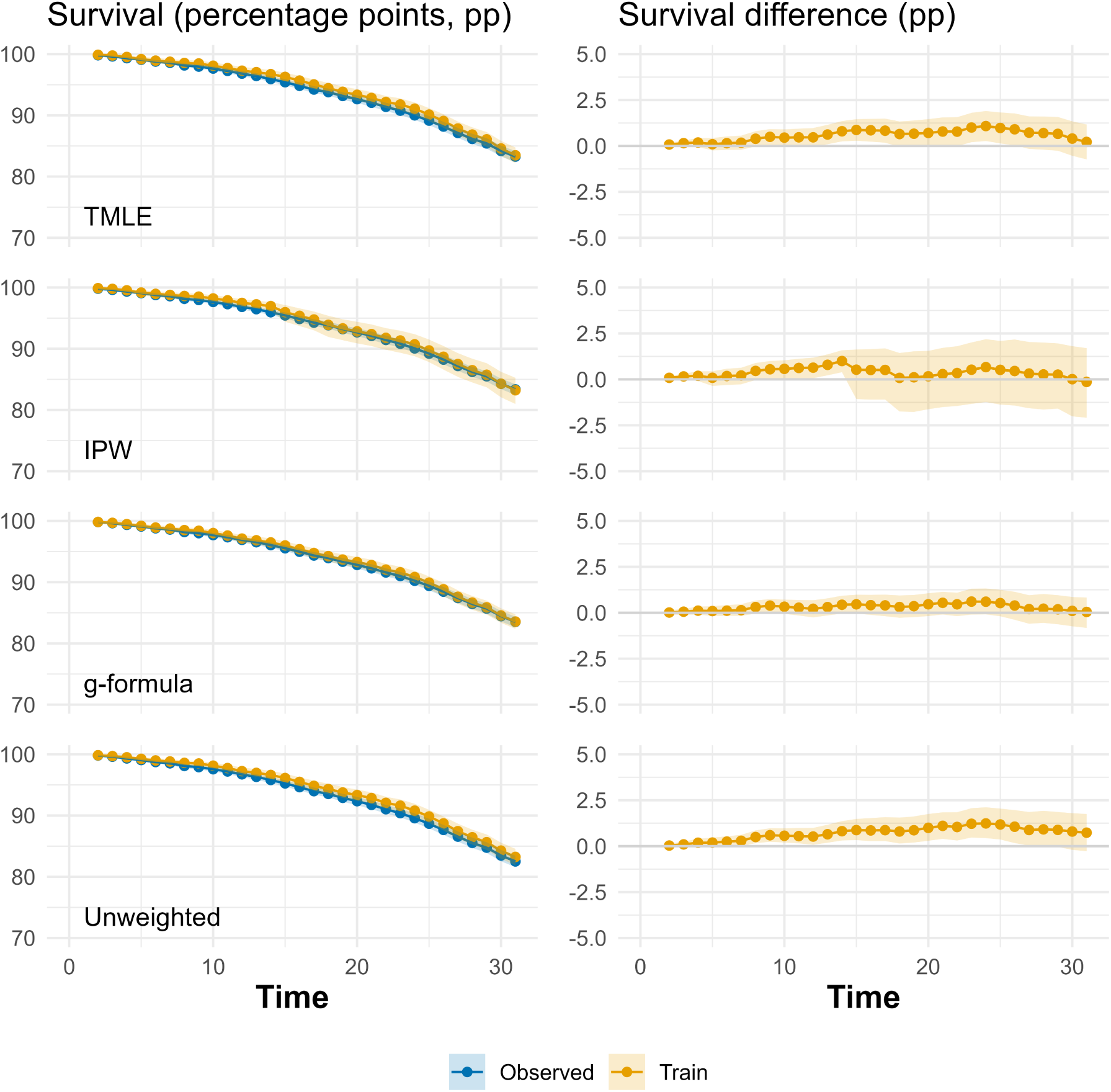
Counterfactual survival curves and survival probability differences for all-cause mortality under the ‘Observed’ vs. ‘Train’ treatment rules constructed using four methods. The top row shows results from a targeted minimum loss-based estimation (TMLE) procedure, which combines inverse probability weighting (IPW) and g-formula methods using flexible machine learning methods. The next two rows show results from stand-alone parametric IPW and g-formula estimators. The bottom row shows unweighted survival curves. Blue curves correspond to the ‘Observed’ treatment rule and orange curves correspond to the ‘Train’ treatment rule. Shaded areas show pointwise 95% confidence intervals. Data source: ONS-LS.

**Extended Data Figure 4:**
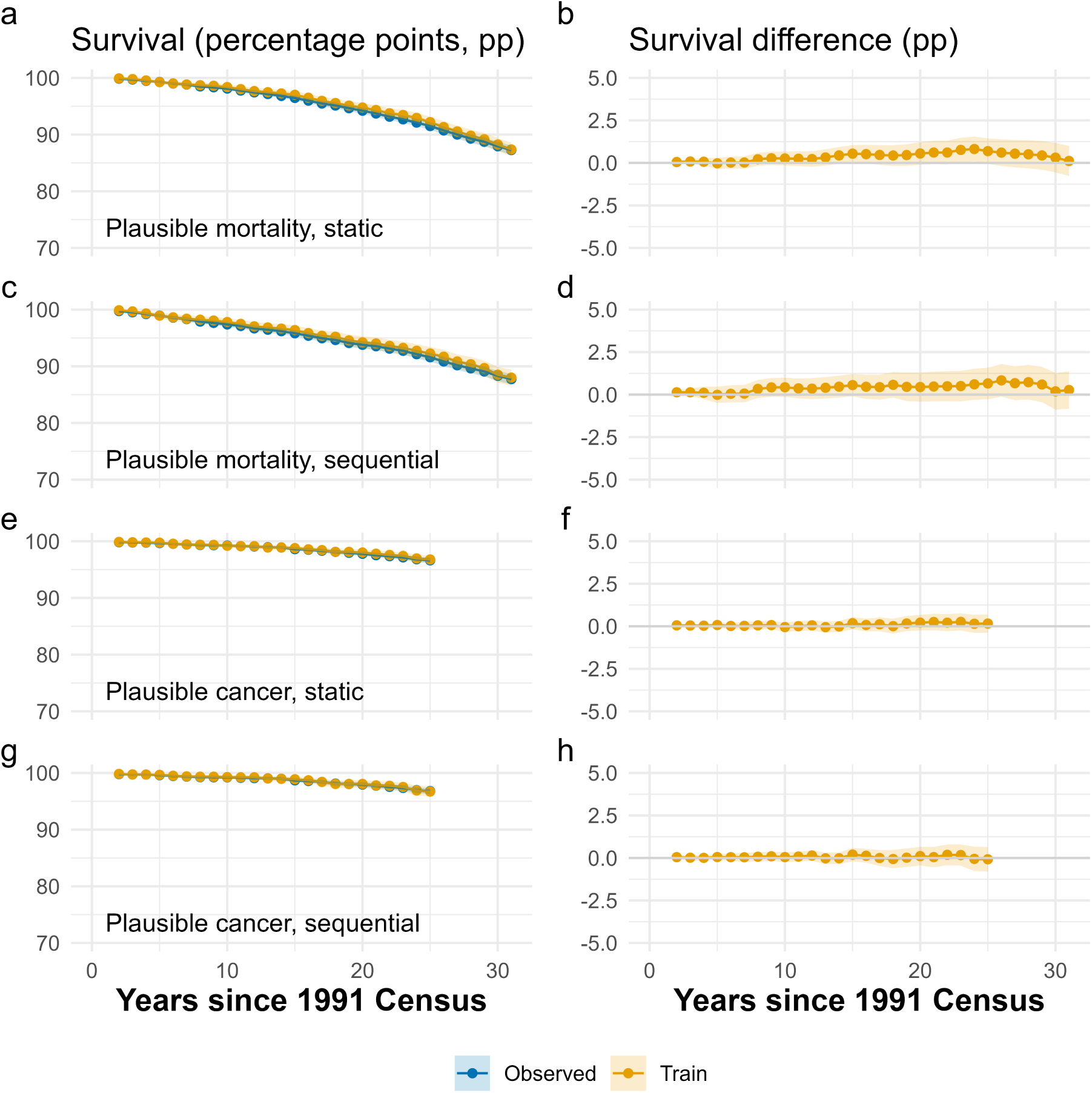
Counterfactual survival curves and survival probability differences for plausible mortality and plausible cancer under the ‘Observed’ (blue) vs. ‘Train’ (orange) treatment rules. Shaded areas show pointwise 95% confidence intervals. Data source: ONS-LS.

**Extended Data Figure 5:**
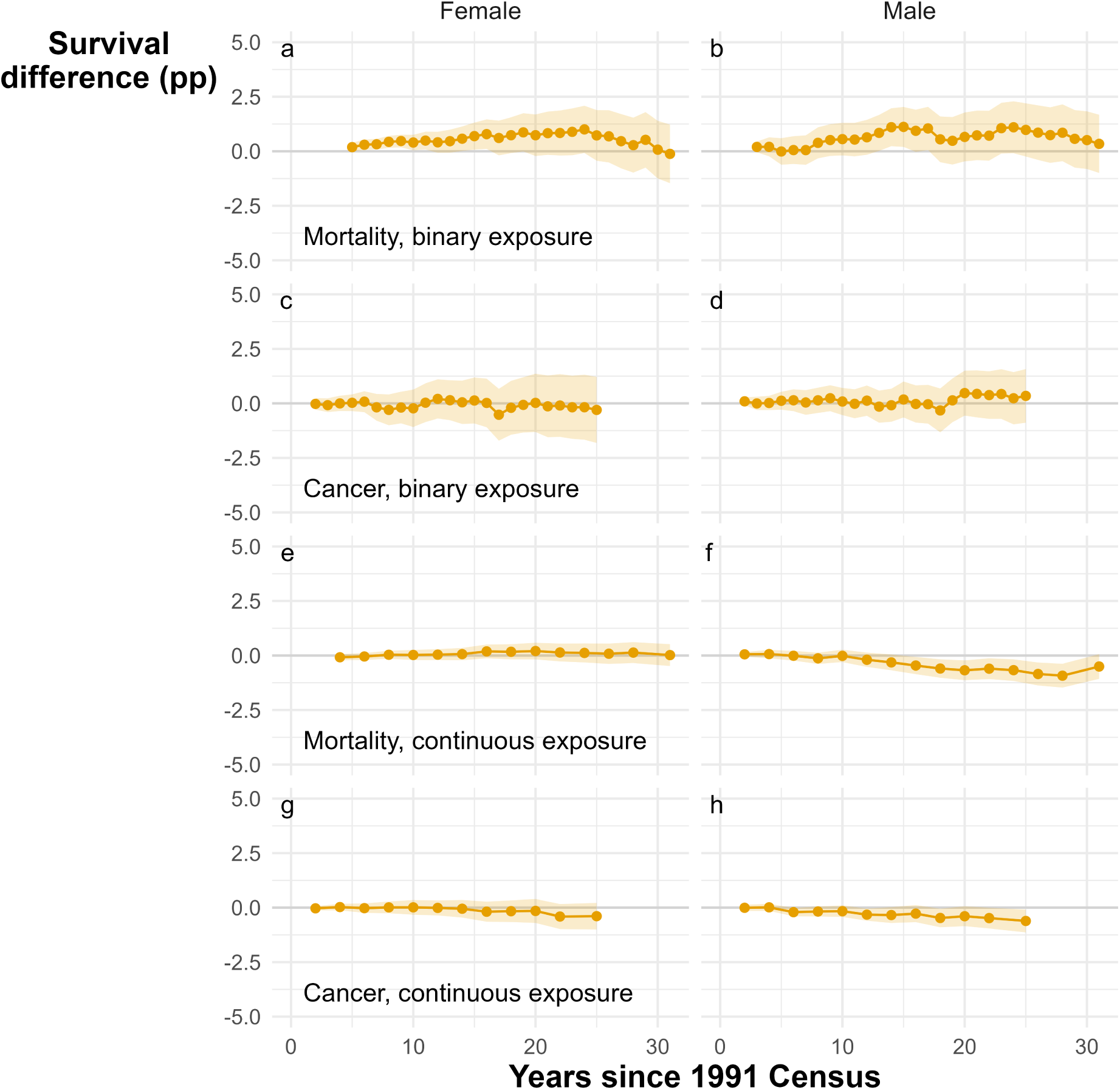
Sex-specific counterfactual survival probabilities for mortality and cancer under the ‘Observed’ vs. the ‘Train’ treatment rules. Shaded areas show pointwise 95% confidence intervals. Data source: ONS-LS.

**Extended Data Figure 6:**
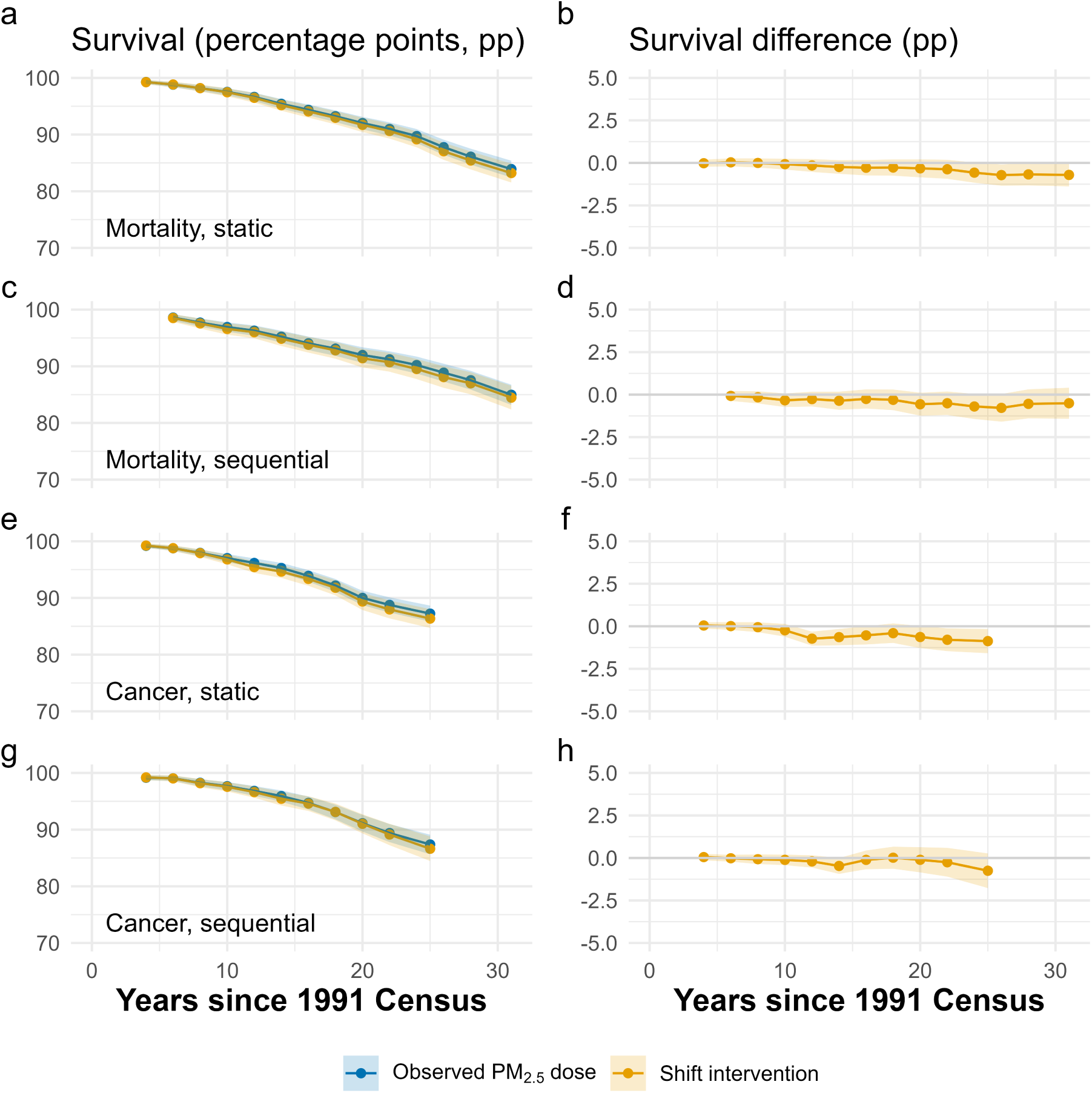
Counterfactual survival curves and survival probability differences for all-cause mortality and all cancers in the subset of LU or train commuters with an estimated walking time to the nearest station of 20 minutes or less. Blue curves correspond to survival under the observed exposure distribution and orange curves correspond to survival under a shift intervention to reduce each individual’s exposure by 30%. Shaded areas show pointwise 95% confidence intervals. Data source: ONS-LS.

**Extended Data Figure 7:**
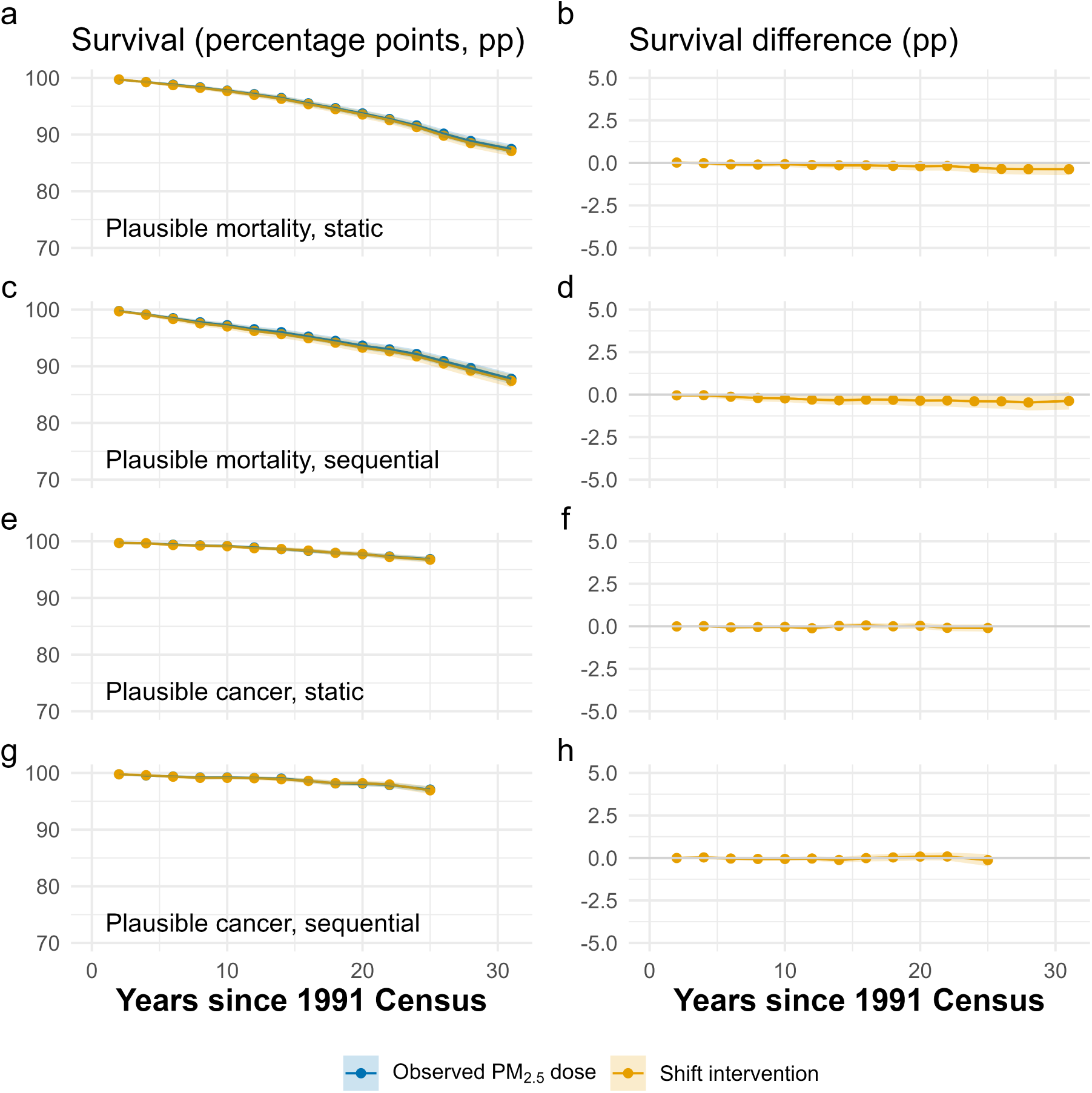
Counterfactual survival curves and survival probability differences for plausible mortality and plausible cancer under the observed exposure vs. under the shift intervention to reduce exposure by 30%. Blue curves correspond to survival under the observed exposure distribution and orange curves correspond to survival under the shift intervention. Shaded areas show pointwise 95% confidence intervals. Data source: ONS-LS.

**Extended Data Figure 8:**
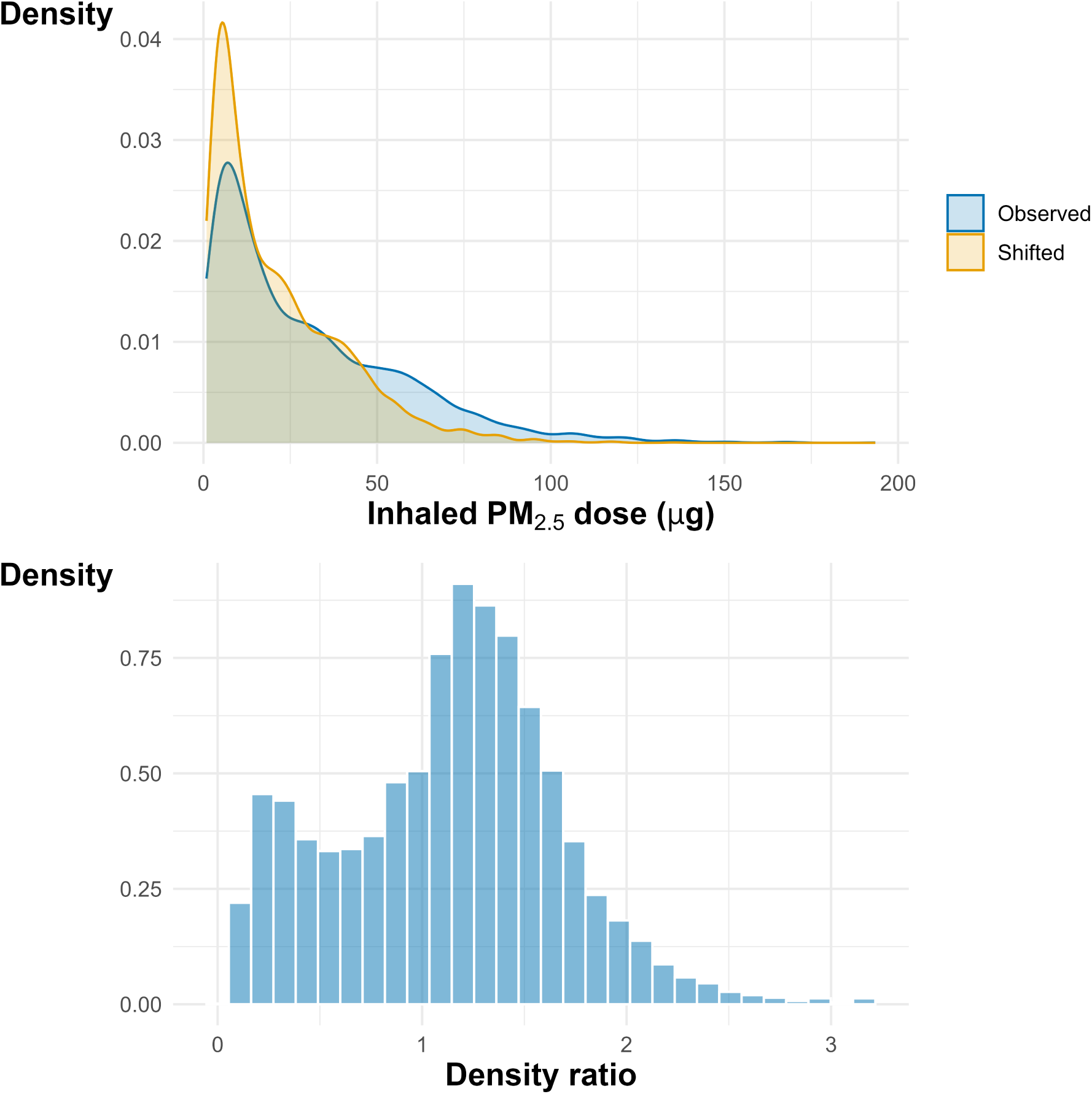
Top: Distribution of inhaled fine particulate matter (PM_2.5_) dose in the observed data vs. under the shift intervention. Bottom: Histogram of density ratio weights for the shift intervention analysis (these are the analogue to the IP weights for the binary exposure analysis). Data source: ONS-LS.

### 3.2 Tables

**Extended Data Table 1:** Estimated hazard ratios from Cox proportional hazards models for all-cause mortality The hazard ratio for the LU commuter exposure represents the hazard ratio for commuting via the LU relative to train travel in the binary exposure analysis. The hazard ratio for commute inhaled PM_2.5_ dose represents the change in hazard associated with a 1 µg increase in inhaled commute PM_2.5_ dose in the continuous exposure analysis. In both analyses, models were adjusted for sex, ethnicity, housing tenure, distance to work, long-term illness, car access, economic activity, social class, marital status, ambient PM_2.5_ exposure, age, and IMD quintile. *Data source: ONS-LS*.

| Exposure variable | Hazard ratio | 95% CI (lower) | 95% CI (upper) |
|---|---|---|---|
| LU commuter | 1.03 | 0.90 | 1.18 |
| Commute inhaled PM<sub>2.5</sub> dose | 0.9998 | 0.997 | 1.002 |

**Extended Data Table 2:** Description of derived covariates

| Covariate | Type | Levels |
|---|---|---|
| Age | Continuous | – |
| Sex | Binary | Male, Female |
| Ethnicity | Categorical | White, Asian, Black, Mixed, Other |
| Economic activity | Categorical | Employed – Full time, Employed – Part time, Self-employed, Student, Other active, Inactive |
| Housing tenure | Categorical | Owner occupier, Private rent, Social rent, Other |
| Car access | Binary | Yes, No |
| Long-term illness | Binary | Yes, No |
| Distance to work | Categorical | 0–4 km, 5–9 km, 10–19 km, 20–29 km, > 30 km, Other |
| Social class | Categorical | Professional, Managerial/technical, Skilled – non-manual, Skilled – manual, Partly skilled, Unskilled |
| Marital status | Categorical | Single, Married/civil partnership, Di-vorced/separated, Widowed/surviving partner |
| LSOA Index of Multiple Deprivation | Categorical | 1 (lowest), 2, 3, 4, 5 (highest) |
| Ambient PM<sub>2.5</sub> exposure | Continuous (binned) | – |
| TfL commute travel time | Continuous (binned) | – |

*Data source: ONS-LS.*

## Notes

### Competing Interest Statement

The authors have declared no competing interest.

### Author Declarations

The Research Accreditation Panel of the United Kingdom Statistics Authority gave ethical approval for this work. We used individual-level pseudo-anonymised data from the UK Office for National Statistics Longitudinal Study dataset in our analyses. All of our analyses were conducted within a Trusted Research Environment and statistical disclosure controls were applied (e.g. suppressing small counts) to prevent re-identification.

## References

1. UITP (International Association of Public Transport). Global Metro Figures 2024 Statistics Brief (UITP, 2025).

2. Smith, J. D. et al. PM2.5 on the London Underground. Environ. Int. 134, 105188 (2020).

3. Azad, S., Luglio, D. G., Gordon, T., Thurston, G. & Ghandehari, M. Particulate matter concentration and composition in the New York City subway system. Atmos. Pollut. Res. 14, 101767 (2023).

4. Martins, V. et al. Factors controlling air quality in different European subway systems. Environ. Res. 146, 35–46 (2016).

5. Saunders, B. M., Smith, J. D., Smith, T. E. L., Green, D. C. & Barratt, B. Spatial variability of fine particulate matter pollution (PM2.5) on the London Underground network. Urban Clim. 30, 100535 (2019).

6. Rivas, I., Kumar, P. & Hagen-Zanker, A. Exposure to air pollutants during commuting in London: are there inequalities among different socio-economic groups? Environ. Int. 101, 143–157 (2017).

7. Xu, B. & Hao, J. Air quality inside subway metro indoor environment worldwide: a review. Environ. Int. 107, 33–46 (2017).

8. Sheikh, H. A., Tung, P. Y., Ringe, E. & Harrison, R. J. Magnetic and microscopic investigation of airborne iron oxide nanoparticles in the London Underground. Sci. Rep. 12, 20298 (2022).

9. Seaton, A. et al. The London Underground: dust and hazards to health. Occup. Environ. Med. 62, 355–362 (2005).

10. Cooper, D. M. & Loxham, M. Particulate matter and the airway epithelium: the special case of the underground? Eur. Respir. Rev. 28, 190066 (2019).

11. Chetty, R. et al. The association between income and life expectancy in the United States, 2001– 2014. JAMA 315, 1750–1766 (2016).

12. Singh, T. et al. Noise exposure on the London Underground, an observational study over a decade. Laryngoscope 130, 2891–2895 (2020).

13. World Health Organization Regional Office for Europe. Environmental Noise Guidelines for the European Region (WHO Regional Office for Europe, 2018).

14. Mak, J. et al. Occupational exposure to particulate matter and staff sickness absence on the London underground. Environ. Int. 185, 108529 (2024).

15. Mak, J. et al. Mortality in a cohort of Transport for London workers. Sci. Rep. 16, 14917 (2026).

16. Patterson, R. et al. Associations between commute mode and cardiovascular disease, cancer, and all-cause mortality, and cancer incidence, using linked Census data over 25 years in England and Wales: a cohort study. *Lancet Planet*. Health 4, e186–e194 (2020).

17. Stensrud, M. J. & Hernán, M. A. Why test for proportional hazards? JAMA 323, 1401–1402 (2020).

18. Miyashita, L. et al. Underground railway particulate matter and susceptibility to pneumococcal infection. EBioMedicine 80, 104063 (2022).

19. Li, W. et al. Airborne magnetic nanoparticles pose pulmonary risks to urban commuters evidenced by Hangzhou and Zhengzhou subways. Nature Cities 3, 234–241 (2026).

20. Motlagh, N. H. et al. Transit pollution exposure monitoring using low-cost wearable sensors. Transportation Research Part D: Transport and Environment 98, 102981 (2021).

21. Wang, X. et al. The characteristics of particulate matter in different subway station environmental control systems. Heliyon 9, e20116 (2023).

22. Van Ryswyk, K. et al. Impacts of Subway System Modifications on Air Quality in Subway Platforms and Trains. Environmental Science & Technology 55, 11133–11143 (Aug. 2021).

23. Metcalfe, R. D. & Roth, S. Making the Invisible Visible: The Impact of Revealing Indoor Air Pollution on Behavior and Welfare NBER Working Paper 33510 (National Bureau of Economic Research, 2025).

24. Díaz, I., Williams, N., Hoffman, K. L. & Schenck, E. J. Nonparametric causal effects based on longitudinal modified treatment policies. J. Am. Stat. Assoc. 118, 846–857 (2023).

25. Díaz, I., Hoffman, K. L. & Hejazi, N. S. Causal survival analysis under competing risks using longitudinal modified treatment policies. Lifetime Data Anal. 30, 213–236 (2024).

26. Williams, N. T. & Díaz, I. lmtp: an R package for estimating the causal effects of modified treatment policies. Obs. Stud. 9, 103–122 (2023).

27. van der Laan, M. J. & Rose, S. Targeted Learning: Causal Inference for Observational and Experimental Data (Springer, 2011).

