## Supplementary materials for "The long-term health impact of air pollution exposure on the London Underground"

### Supplementary appendix for ‘The long-term health impact of air pollution exposure on the London Underground’

#### 1 Summary

This file provides supplementary appendices for the manuscript ‘The long-term health impact of air pollution exposure on the London Underground’. Throughout, LU refers to the London Underground. Appendix A describes the construction of our $PM_{2.5}$ exposure estimates. Appendix B provides further details on our data pre-processing steps. Appendix C describes our causal model, estimands, and identifying assumptions. Appendix D gives a more in-depth explanation of the treatment rules we use to define our longitudinal modified treatment policies (LMTPs). Appendix E provides technical information on our estimation strategy.

[*]Joint first author.
[†]Joint first author.

### A Construction of $PM_{2.5}$ pollution exposure estimates

#### A.1 Daily $PM_{2.5}$ exposure simulation for 2019 rail transit users

To simulate the likely contribution of LU air pollution to the total daily inhaled $PM_{2.5}$ doses of rail transit users, we assembled a routable version of London's rail network. All links available in the network came from NUMBAT 2019, Transport for London's (TfL's) multi-rail demand dataset, with which we merged travel time information between stops from official transit schedules. For all LU network links we added measured $PM_{2.5}$ concentrations from Smith *et al.*[1]. For all links that are above ground or not recorded by Smith *et al.*[1], we assumed that pollution levels inside the train corresponded to ambient $PM_{2.5}$ concentrations. We hence set the link-level $PM_{2.5}$ concentration for above-ground links to the average of the ambient concentration reported at the origin and destination stations in the 2019 London Atmospheric Emissions Inventory (LAEI).

The NUMBAT network data also contain boarding and alighting links which feature information about possible interchanges and walk times between platforms. We assumed that $PM_{2.5}$ pollution on those links was equal to ambient pollution levels. This is a conservative approach as it is well established that $PM_{2.5}$ pollution on platforms and within underground stations is above ambient levels; our approach will therefore underestimate the total inhaled $PM_{2.5}$ dose of rail transit users. We added representative wait times to the boarding links to model the fact that individuals will have to wait for a train on the platform: we assumed a 2-minute wait for LU, Docklands Light Railway (DLR), Elizabeth line, and tram links, a 3-minute wait for Overground links, and a 5-minute wait for National Rail links. Finally, for the 13% of links that are in the NUMBAT network data but do not appear in our schedule information, we imputed travel times based on mode-specific speeds and the link length. The final data contained travel time and $PM_{2.5}$ pollution concentration for each link of London's rail transit network.

The NUMBAT 2019 data also contain modelled volumes of travellers across almost all used origin and destination pairs in the network, including the likely route that a traveller took. We used our assembled network to compute the overall travel time and average $PM_{2.5}$ pollution exposure for each route on which individuals can travel. These data could then be collapsed to compute the pollution dose that the average person departing from a station inhales or to identify “low-pollution alternatives”, i.e. routes with similar travel times but different pollution exposure between stops.

To quantify the contribution of rail transit to total daily inhaled dose, we simulated 10,000 rail transit users. The goal of the simulation was to get a first approximation of how important underground pollution exposure might be for total daily inhaled doses. We assumed that each user spent a certain number of hours using rail transport, indoors, and outdoors at ambient levels. In each environment a person was exposed to the respective $PM_{2.5}$ concentration and we assumed a constant respiration rate of $0.012\,m^3/min$ throughout the day, consistent with mild activity.

The time and exposure in transit were determined indirectly as follows: from the London Travel Demand Survey for 2019 we derived the distribution of rail transit trip stages (the parts of a trip made on a single mode) that a typical rail transit user conducts on an average day of the week: 10% of users conduct 1, 60% conduct 2, 8% conduct 3, 17% conduct 4, and the remaining 5% of users conduct 5, 6, 7, or 8 trip stages at roughly equal shares. For each simulated user we sampled a number of trip stages from this distribution. We then selected routes on which the person travelled by sampling from all possible routes using the NUMBAT 2019 route-level flows as sampling weights. While the first trip was sampled at random, we selected subsequent trips in a chained manner so that each traveller returned to their origin station at the end of the day. We computed the total time and the dose that a person inhaled along all routes while in transit.

The fraction of time spent in outdoor environments at ambient pollution levels was sampled randomly from a Beta distribution with shape parameters 1 and 39, implying that the average person spent around 36 minutes outside at ambient pollution concentrations. The corresponding ambient pollution concentration was sampled from the 2019 LAEI. Finally, we computed each simulated individual's time spent indoors as the residual time after subtracting time outdoors and in transit. We sampled indoor pollution concentrations from the distribution of average household-level $PM_{2.5}$ concentrations measured by Metcalfe & Roth[2]. Their indoor pollution measurements were conducted at household residences in the London Borough of Camden. We assumed that their measured distribution of residential indoor $PM_{2.5}$ concentrations was representative of the London average indoor concentration at both residences and indoor workplaces.

We simulated that the average London rail transit user spent around 22 hours per day indoors, 35 minutes at ambient concentrations outdoors, and 76 minutes travelling on the rail network (first row in Figure 1 of the main text). These averages were broadly in line with time use patterns in the UK[3], though our estimated outdoor time was slightly lower than general population estimates reported in a meta-analysis of previous studies from Europe and the United States[4]. When compared to the aggregate statistics of the London Travel Demand Survey, our simulated average total daily time in transit of 76 minutes was higher than the daily time in transit of the average Londoner. This was expected, however, because the simulation was restricted to rail transit users rather than the general population.

#### A.2 $PM_{2.5}$ exposure computations for 1991 commuters

To construct historical doses of LU $PM_{2.5}$ on different commute routes, we relied on the routable 2019 NUMBAT network but dropped all links that were not available in 1991. This included a large fraction of DLR links that opened after 1991, the Jubilee line extension, and the Tramlink network in Croydon and surrounding areas. Since no historical measurements of air pollution inside carriages are available, we continued to use the concentrations measured by Smith *et al.*[1] for our historical simulation. It is unclear whether this would result in an over- or underestimation of historical LU $PM_{2.5}$ concentrations. On the one hand, pollution might accumulate over time inside tunnels so that there are reasons to believe that 1991 $PM_{2.5}$ concentrations could have been lower than concentrations in 2017–19. On the other hand, air conditioning systems which filter air and reduce $PM_{2.5}$ pollution inside carriages did not exist on the LU before 2010, so pollution could have been higher. Since 2010, new carriages that feature air conditioning have been introduced on the sub-surface Metropolitan, Hammersmith & City, Circle, and District lines. This could contribute to the low pollution concentrations observed on those lines; however, these sub-surface lines have always been well ventilated as they run close to the surface. Hence it is unclear whether the introduction of air conditioning had a large impact on in-carriage pollution levels on those lines. On the deep-level LU network, which is most polluted and which includes the Victoria, Northern, Bakerloo, Piccadilly, Central, and Jubilee lines, air conditioning is still not available. The deep, poorly ventilated tunnels of these lines have historically been deemed inappropriate for air conditioning. New air-conditioned carriages are being introduced on the Piccadilly line; they are the first carriages on a deep-level LU line to have air conditioning.

We linked commute $PM_{2.5}$ pollution exposure data to the Office for National Statistics Longitudinal Study (ONS-LS) based on residence and workplace Lower Super Output Area (LSOA) pairs. An LSOA is a geographic unit of the UK Census. Our study area covered all 5,553 LSOAs from the 2011 UK Census that are located inside the M25. The median LSOA inside the M25 covers an area of about 22 hectares. Each LSOA is made up of an average of five whole Output Areas (OAs), the smallest available geographic unit in the UK Census.

Based on the residence and workplace LSOA as well as the reported commute mode, we aimed to infer the likely route that an individual used to travel to work. The NUMBAT data inform us about the likely route that a person takes to travel from one station to another. To connect the LSOA information to the station information, we augmented our transit network with walking links: we first introduced links between each station and the OA in which the station is located. We then connected each OA to all neighbouring OAs and to all OAs within 1 km using the shortest path between OA centroids on the walking network. Based on the resulting network, we computed the shortest path between all OA centroids in London. In a final step, we aggregated the resulting origin–destination travel times and pollution concentrations between OAs up to the LSOA-pair level. This gave us estimates of travel times and likely pollution concentrations between LSOAs when walking and using the rail transit network. The granular computation based on all 826 million OA pairs had the advantage that it allowed us to identify LSOA origin–destination pairs where the likely pollution exposure is sensitive to the exact origin or destination location within the LSOA. We flagged such origin–destination pairs as likely being subject to measurement error.

A limitation of our approach is that we are missing the historical bus transit network. This implies that individuals who live or work far from any rail transit station but report travelling by LU were assumed to walk to the station that lies on their shortest path. In reality, those individuals might take a bus first and, depending on the bus route, might travel to a very different rail transit station than we inferred. For that reason, we flagged all individuals with a walking time of more than 20 minutes and excluded them in a sensitivity analysis (Extended Data Figure 6 in the main text).

### B Data pre-processing

#### B.1 Definition of plausible mortality and plausible cancer

We classified causes of mortality into twenty aggregated categories using International Classification of Diseases, ninth and tenth revision (ICD-9 and ICD-10) codes. Deaths were considered ‘plausible mortality’ if they fell into the categories of ‘ischaemic heart disease’, ‘stroke’, ‘pulmonary disease’, ‘lung cancer’, ‘other cancers’, ‘other circulatory disease’, or ‘nervous system disease’. These categories comprised around 80% of total deaths.

We used ICD-9 and ICD-10 codes for site of cancer growth to identify ‘plausible cancer’ outcomes. We classified a cancer as plausible if its site of growth was one of ‘lung’, ‘oral cavity’, ‘nasal cavity’, ‘pharynx’, ‘nasopharynx’, ‘larynx’, ‘oesophagus’, ‘stomach’, ‘colorectum’, ‘pancreas’, ‘liver/bile duct’, ‘renal pelvis’, ‘bladder’, ‘ovary’, ‘cervix’, or ‘myeloid leukaemia’. Plausible cancers comprised around one-third of total cancer diagnoses.

#### B.2 Censoring

The ONS-LS has a common administrative censoring year of 2021 for mortality and 2015 for cancer registrations. The main source of non-administrative censoring is emigration from the UK. Emigrations are recorded when an individual de-registers from the National Health Service (NHS) upon leaving the country. However, it is not compulsory to de-register from the NHS on emigration. This means that fewer than 50% of emigrations are recorded in the ONS-LS, and many individuals will not be classed as having exited the ONS-LS even though they have left the UK. These individuals are considered ‘lost to follow-up’.

We defined our censoring procedure for static treatment rules as follows:

- If an individual did not have a death record in the ONS-LS and they were present at the 2011 Census, we set the censoring year to the end of follow-up (2021 for mortality outcomes and 2015 for cancer outcomes).
- If an individual did not have a death record in the ONS-LS and they were not present at the 2011 Census, we set the censoring year to the last Census year in which they were observed (for example, if an individual was observed in 1991 and 2001 but not in 2011, we set the censoring year to 2001).
- If an individual had a death record in the ONS-LS, we set the censoring year to their observed year of death.

Our sequential treatment rules were more demanding because they required us to have non-missing covariate values across all three Census waves. We therefore defined our censoring procedure for sequential treatment rules as follows:

- If an individual did not have a death record in the ONS-LS and they were present in all three Census waves with no missing covariates in any Census wave, we set the censoring year to 2021.
- If an individual did not have a death record in the ONS-LS but they were not present or had missing data at a Census wave, we set the censoring year to the last Census year in which they were observed with complete covariate information.
- If an individual had a death record in the ONS-LS and they were observed at all Census waves with no missing covariate information prior to their death, the censoring year was set to the year of death.
- If an individual had a death record in the ONS-LS but they were either not observed in a Census or had missing data prior to the year of death, then the censoring year was set to the last Census year in which they were observed with complete covariate information.

Our censoring rules are conservative, in the sense that if an individual was missing at a Census wave, we immediately censored them at the previous Census wave. For example, if an individual was missing from the Census in 2001 then we censored them in 1991. This is because we do not know when the individual was lost to follow-up between 1991 and 2001. Our approach minimises the possibility of individuals being falsely included in the ‘at-risk’ set in time periods in which they have been lost to follow-up, at the expense of possibly removing some individuals from the ‘at-risk’ set in periods in which they are in fact at risk.

### C Causal model, estimands, and identifying assumptions

The observed data at each time point $t = 1, \ldots, \tau$, where $\tau$ is the final period of follow-up, are $O_t = (\tilde{Y}_t, X_t, A_t, C_t)$ where $Y_t$ is an indicator for the event of interest not having occurred by period $t$ (i.e. $Y_t = 1$ implies the event has not yet happened at $t$), $X_t$ is a vector of (possibly) time-varying covariates, $A_t$ is the treatment variable at time $t$, $C_t$ is an indicator variable for remaining uncensored at time $t$ ($C_t = 1$ if the individual has not been censored), and $\tilde{Y}_t = C_t Y_t$. In our static treatment settings the treatment variable $A$ and covariates $X$ are observed once at baseline – in this case, the observed data are $O_t = (\tilde{Y}_t, X, A, C_t)$.

In some settings we have competing events – for example, an individual cannot get cancer if they have already died. In these cases, we observe an additional indicator variable $D_t$ denoting the occurrence of the competing event (i.e. $D_t = 1$ denotes that the competing event has occurred by time $t$), and the observed data are $O_t = (\tilde{Y}_t, X_t, A_t, C_t, D_t)$. We denote the history of a random variable as $\bar{X}_t = (X_1, \ldots, X_t)$, the future of a random variable as $\underline{X}_t = (X_t, \ldots, X_\tau)$, and the support of a random variable using calligraphic font (e.g. $\mathcal{X}_t$ denotes the support of $X_t$). We write $\bar{A}$, suppressing the subscript $t$, to denote the history of a variable over the entire follow-up period. We use $H_t = (\bar{A}_{t-1}, \bar{X}_t)$ to denote the history of treatment and covariates up to just before $A_t$.

We define our causal estimands in terms of *Longitudinal Modified Treatment Policies* (LMTPs)[5]. An intervention $A_t^{\mathbb{d}}$ is an LMTP if it can be defined recursively as $A_t^{\mathbb{d}} = \mathbb{d}(A_t(\bar{A}_{t-1}^{\mathbb{d}}), H_t(\bar{A}_{t-1}^{\mathbb{d}}))$ where $\mathbb{d}(a_t, h_t)$ is some user-specified function, $A_t(\bar{A}_{t-1}^{\mathbb{d}})$ is defined as the *natural value of treatment* at time $t$ under the intervention up to time $t-1$[6,7], and $H_t(\bar{A}_{t-1}^{\mathbb{d}})$ is the history up to $t$ under the intervention. For concreteness, imagine that there are two time periods, $t = 1$ and $t = 2$. An LMTP is then any intervention where $A_1^{\mathbb{d}} = \mathbb{d}(A_1, H_1)$ and $A_2^{\mathbb{d}} = \mathbb{d}(A_2(A_1^{\mathbb{d}}), H_2(A_1^{\mathbb{d}}))$. In the static treatment setting, an intervention $A^{\mathbb{d}}$ is an LMTP if it can be expressed as $A^{\mathbb{d}} = \mathbb{d}(A, X)$. Throughout Appendices C and E, $\mathbb{d}$ denotes a generic LMTP; the assumptions and results below apply to each of the treatment rules $\mathbb{d}$ and $\mathbb{d}'$ defined in Appendix D.

LMTPs provide a unifying framework which nests many classes of intervention. For example, static ‘always-treat’ vs. ‘never-treat’ interventions can be represented by $\mathbb{d}(a_t, h_t) = 1$ and $\mathbb{d}(a_t, h_t) = 0$, respectively. Additive shift interventions, where the natural value of treatment is shifted by some amount $\delta$, can be represented as $\mathbb{d}(a_t, h_t) = a_t + \delta$. The advantage of allowing the treatment rule $\mathbb{d}$ to depend both on the natural value of treatment and the covariate history is that it can avoid conceptual problems arising from infeasible interventions (e.g. setting every individual’s treatment to the same level regardless of its natural value) or positivity violations (assigning individuals to a treatment level which is impossible given their covariates).

We formalise our causal framework as a nonparametric structural equation model[8]. That is, for each time point $t$ we assume the existence of deterministic functions $f_{D,t}, f_{Y,t}, f_{X,t}, f_{A,t}, f_{C,t}$ such that

$$
\begin{aligned}
D_t &= f_{D,t}(C_{t-1}, A_{t-1}, H_{t-1}, U_{D,t}) \\
Y_t &= f_{Y,t}(D_t, C_{t-1}, A_{t-1}, H_{t-1}, U_{Y,t}) \\
X_t &= f_{X,t}(Y_t, D_t, C_{t-1}, A_{t-1}, H_{t-1}, U_{X,t}) \\
A_t &= f_{A,t}(H_t, U_{A,t}) \\
C_t &= f_{C,t}(A_t, H_t, U_{C,t}),
\end{aligned}
$$

where $(U_{D,t}, U_{Y,t}, U_{X,t}, U_{A,t}, U_{C,t})$ are exogenous variables.

Our causal model generates potential outcomes $Y_t(\bar{A}^{\mathbb{d}})$ indexed by the LMTP of interest[9,10]. Our estimands of interest are contrasts between counterfactual survival curves under alternative LMTPs $\mathbb{d}$ and $\mathbb{d}'$:

$$
S_t^{\mathbb{d}'} - S_t^{\mathbb{d}} = \mathrm{E}[Y_t(\bar{A}^{\mathbb{d}'})] - \mathrm{E}[Y_t(\bar{A}^{\mathbb{d}})]. \tag{1}
$$

At any time $t$, Equation 1 can be interpreted as “the absolute difference between the probability of surviving beyond $t$ if all individuals in the cohort had been treated according to LMTP $\mathbb{d}'$ versus LMTP $\mathbb{d}$”.

We make the following identifying assumptions:

**A1** (Supported treatment intervention)**.** If $(a_t, h_t) \in \mathcal{A}_t \times \mathcal{H}_t$ then $(\mathbb{d}(a_t, h_t), h_t) \in \mathcal{A}_t \times \mathcal{H}_t$ for all $t = 1, \ldots, \tau$.

**A2** (Positivity of the censoring mechanism)**.** $\mathbb{P}(C_t = 1 \mid C_{t-1} = 1, Y_t = 1, D_t = 0, A_t, H_t) > 0$ a.s.

**A3** (Strong sequential randomisation of treatment)**.**

$$U_{A,t} \perp\!\!\!\perp (\underline{U}_{D,t+1}, \underline{U}_{Y,t+1}, \underline{U}_{X,t+1}, \underline{U}_{A,t+1}) \mid (H_t, Y_t = 1, D_t = 0, C_t = 1)$$

**A4** (Strong sequential randomisation of censoring)**.**

$$U_{C,t} \perp\!\!\!\perp (\underline{U}_{D,t+1}, \underline{U}_{Y,t+1}, \underline{U}_{X,t+1}, \underline{U}_{A,t+1}) \mid (A_t, H_t, Y_t = 1, D_t = 0, C_t = 1)$$

Assumption A1 states that if $a_t$ is a possible treatment level then the intervened value $\mathbb{d}(a_t, h_t)$ must also be possible, for all possible values of $h_t$. One way this assumption could be violated is in the case of an additive shift intervention of the form $\mathbb{d}(a_t, h_t) = a_t - \delta$. For some individuals with very low commute $PM_{2.5}$ exposure, $\mathbb{d}(a_t, h_t) = a_t - \delta < 0$ for some values of $\delta$. However, $PM_{2.5}$ exposure cannot be negative, so $\mathbb{d}(a_t, h_t) \notin \mathcal{A}_t$. We rule out this possibility by focusing on multiplicative shifts.

For our sequential treatment rules, exposure is only measured at Census waves; between waves we define $A_t$ as the held value from the most recent wave and extend $H_t$ to include the time elapsed since that wave (see Appendix E.1 for details). Assumption A1 is stated for all $t = 1, \ldots, \tau$ and, under this construction, continues to apply in non-Census years without modification: it requires the shifted held value to lie within the empirical support of the held exposure among individuals sharing the relevant history. Assumption A2 requires that for every possible value of the history $h_t$ there is positive probability of having uncensored individuals at time $t$.

Assumptions A3 and A4 are sufficient to identify the effect of an LMTP which prevents loss to follow-up. Assumption A3 states that among uncensored, event-free individuals, all common causes of treatment at time $t$ and future treatments, events, and covariates are included in $H_t$. For our static treatment rules, this assumption reduces to a standard conditional exchangeability (or unconfoundedness) assumption. Assumption A4 states that among uncensored, event-free individuals, all common causes of censoring at time $t$ and future events and covariates are included in $H_t$.

Under Assumptions A1–A4 our causal estimands (counterfactual survival curves) can be identified from the observational data as a sequential regression functional:

**Proposition 1** (Díaz *et al.*[11])**.** *Suppose we are interested in the counterfactual survival probability* $S_{t'}^{\mathbb{d}}$ *(Equation 1) at time* $t'$ *under treatment rule* $\mathbb{d}$*. Let* $R_t = \mathbb{1}\{D_t = 0, Y_t = 1\}$ *denote an indicator equal to one if neither the event of interest nor the competing event has occurred by time* $t$*. Let* $Z_t = \mathbb{1}\{D_t = 1, Y_t = 1\}$ *denote an indicator equal to one if the competing event has occurred but the event of interest has not. Set* $q_{t'} = Y_{t'}$*,* $R_{t'} = 1$*, and* $Z_{t'} = 0$*. For* $t = t' - 1, \ldots, 1$ *recursively define*

$$q_t : (a_t, h_t) \mapsto \mathrm{E}\left[R_{t+1} \times q_{t+1}(A_{t+1}^{\mathbb{d}}, H_{t+1}) + Z_{t+1} \mid C_t = R_t = 1, A_t = a_t, H_t = h_t\right], \tag{2}$$

*and define* $\theta_{t'} = \mathrm{E}\left[q_1(A_1^{\mathbb{d}}, X_1)\right]$*. Under Assumptions A1–A4,* $S_{t'}^{\mathbb{d}} = \mathrm{E}\left[Y_{t'}(\bar{A}^{\mathbb{d}})\right]$ *is identified by* $\theta_{t'}$*.*

### D Treatment rules

In this section, we specify the treatment rules used to define our LMTPs of interest.

#### D.1 Static treatment rules

In our static treatment setting we have a time-invariant treatment $A$ and 1991 baseline covariates $X$. For the binary exposure analysis, $A$ is equal to one if an individual was commuting on the LU in 1991 and zero if they were commuting on the train. For the continuous exposure analysis under the shift intervention, $A$ is equal to the estimated cumulative $PM_{2.5}$ exposure on the quickest TfL route to work in 1991. Let $V$ denote the component of $X$ giving an individual's distance to work in 1991, in the categories 0–4 km, 5–9 km, 10–19 km, 20–29 km, or $\geq 30$ km. Let $W$ denote an individual's average $PM_{2.5}$ exposure on the quickest route to work in 1991. We define our treatment rules using the following LMTPs:

**Binary exposure**

$$A^{\mathbb{d}} = \mathbb{d}(A, X) = A$$

$$A^{\mathbb{d}'} = \mathbb{d}'(A, X) = 0$$

**Continuous exposure**

$$A^{\mathbb{d}} = \mathbb{d}(A, X) = A$$

$$A^{\mathbb{d}'} = \mathbb{d}'(A, X) = \begin{cases} 0.7A & \text{if } 0.7A > Q_{A|V}(0.05) \text{ and } W > 20\,\mu\text{g}/\text{m}^3 \\ A & \text{otherwise} \end{cases}$$

where $Q_{A|V}(\cdot)$ is the quantile function of the conditional distribution of $A$ given $V$. In the binary exposure analysis, our treatment rules correspond to a comparison of observed commute modes vs. a hypothetical intervention where people commuting on the LU are assigned to commute on the train. In the continuous exposure analysis, our treatment rules correspond to a shift intervention where commuters are assigned to receive 70% of their observed commute $PM_{2.5}$ exposure, whenever the shifted exposure lies above the 5th percentile of the observed exposure distribution for people with the same distance to work and whenever their average commute $PM_{2.5}$ is above $20\,\mu\text{g}/\text{m}^3$.

The percentile condition is designed to prevent positivity violations which could occur for individuals in the lower tail of the conditional exposure distribution. The condition on average commute $PM_{2.5}$ exposure is designed to identify commuters who spend a substantial portion of their commute on the LU. Since $20\,\mu\text{g}/\text{m}^3$ is higher than ambient $PM_{2.5}$ concentrations, which we use to assign average exposures for above-ground train routes, having an average commute $PM_{2.5}$ exposure higher than $20\,\mu\text{g}/\text{m}^3$ suggests that an individual spends at least part of their commute on the LU (where concentrations are generally much higher). For individuals whose average commute $PM_{2.5}$ exposure is lower than $20\,\mu\text{g}/\text{m}^3$, we assume that they do not spend a substantial portion of their commute on the LU, and hence would not be affected by a hypothetical intervention to reduce $PM_{2.5}$ levels on the LU network.

We chose to simulate a 30% reduction in $PM_{2.5}$ exposure as a similar reduction in below-ground $PM_{2.5}$ was reported following an intervention to modernise the rolling stock on a Toronto metro line[12].

#### D.2 Sequential treatment rules

Defining feasible sequential interventions is more challenging. This is because there are some individuals for whom it does not make sense to assign certain values of the treatment at certain time periods. To see this, consider individuals who had moved out of London by the 2001 Census wave. It would not make sense to imagine a hypothetical intervention which assigns these individuals to commute on the LU, because there is no actionable intervention which would bring this about. Such an intervention would also not make sense for individuals who retire or stop working in subsequent Census waves, since these individuals are by definition not commuting to work. Furthermore, we cannot emulate an intervention in non-Census years because we do not observe the true covariate and treatment values during these periods.

In this subsection, to simplify notation, the index $t = 1, 2, 3$ refers to the 1991, 2001, and 2011 Census waves rather than to the finer time grid used in Appendices C and E.

To mitigate these issues, we define our sequential treatment rules in terms of interventions at feasible time points (Census waves) on the subset of our cohort for whom it makes sense to define such an intervention. For the binary exposure analysis, we define $A_t$ as the commute mode at Census wave $t$, taking the values ‘LU’, ‘train’, or ‘other’ (any other commute mode, working from home, or not working). By construction of the cohort, $A_1$ is either ‘LU’ or ‘train’.

For the continuous exposure analysis, we define $A_t$ as the commute $\mathrm{PM}_{2.5}$ exposure at Census wave $t$ (that is, the exposure from commuting at that wave, not exposure accumulated across waves). For people who stop commuting on the LU or the train in later Census waves, we set $A_t = 0$. We use the same shift intervention as for the static case. Mechanically, this means that we do not intervene on individuals who stop commuting on the LU or train because their LU or train $\mathrm{PM}_{2.5}$ dose is already zero in that Census wave. In non-Census years, we use the exposure and covariate values at the previous Census wave in our estimation procedure.

Let $V_t$ denote distance to work at Census wave $t$, and let $W_t$ denote average commute $\mathrm{PM}_{2.5}$ exposure on the quickest route to work at time $t$. We define our sequential treatment rules in the following way:

**Binary exposure**

$$A_t^{\mathbb{d}} = A_t$$

$$A_t^{\mathbb{d}'} = \begin{cases} \text{train} & \text{if } A_t = \text{LU} \\ A_t & \text{otherwise} \end{cases}$$

**Continuous exposure**

$$A_t^{\mathbb{d}} = A_t$$

$$A_t^{\mathbb{d}'} = \begin{cases} 0.7A_t & \text{if } 0.7A_t > Q_{A_t|V_t}(0.05) \text{ and } W_t > 20\,\mathrm{\mu g/m^3} \\ A_t & \text{otherwise} \end{cases}$$

The LMTP $A_t^{\mathbb{d}'}$ for the binary exposure corresponds to the treatment rule “if commuting to work on the LU at Census wave $t$, commute on the train instead, and otherwise do nothing”. The LMTP $A_t^{\mathbb{d}}$ corresponds to the observed commute modes. In the continuous exposure analysis, $A_t^{\mathbb{d}'}$ corresponds to the treatment rule “if average commute $\mathrm{PM}_{2.5}$ exposure at Census wave $t$ is above $20\,\mathrm{\mu g/m^3}$, receive 70% of the observed $\mathrm{PM}_{2.5}$ commute exposure at that wave (provided that the shifted exposure is supported), otherwise do nothing” and $A_t^{\mathbb{d}}$ corresponds to the observed exposures.

These treatment rules are feasible, in the sense that they naturally accommodate individuals retiring, leaving London, or switching to alternative commute modes. Because $\mathbb{d}'$ acts on the commute mode that an individual would naturally choose at each Census wave, individuals who switch between the LU and the train at later Census waves do not deviate from either rule: under $\mathbb{d}$ we keep their observed commute modes, and under $\mathbb{d}'$ we switch them to the train at any Census wave where they commute on the LU. We therefore do not censor individuals who switch commute mode.

### E Technical details on estimation approach

We implement a targeted minimum loss-based estimator (TMLE) for $\theta_{t'}$ based on its efficient influence curve (EIC) under the nonparametric model. The EIC-based estimator combines standard g-formula and inverse probability weighting (IPW) methods[13], allowing generic machine learning tools to be used in the estimation procedure whilst retaining valid statistical inference.

We illustrate the difference between our approach and standard methods using the simple example of a static ‘always-treat’ vs. ‘never-treat’ intervention involving a binary treatment $A \in \{0, 1\}$ and no competing risks (a simplified version of the static binary exposure analysis with all-cause mortality outcomes; our actual contrast compares observed commute modes with switching LU commuters to the train, see Appendix D). Extensions to more complex settings are underpinned by the same basic machinery developed for the simple case. The observed data are $O = (O_1, \ldots, O_\tau)$ with $O_t = (\tilde{Y}_t, X, A, C_t)$. Our interest is in the difference between counterfactual survival probabilities at time $t$ under treatment rules $A^{\mathbb{d}} = 1$ and $A^{\mathbb{d}'} = 0$:

$$
\begin{aligned}
& \mathrm{E}[Y_t(A^{\mathbb{d}})] - \mathrm{E}[Y_t(A^{\mathbb{d}'})] \\
=& \mathrm{E}[Y_t(1)] - \mathrm{E}[Y_t(0)].
\end{aligned}
\tag{3}
$$

This estimand corresponds to an average treatment effect for an ‘always-treat’ vs. ‘never-treat’ intervention that also prevents censoring. From now on, we will focus on estimating the generic quantity $\theta_t^a = \mathrm{E}[Y_t(a)]$, since our causal estimand is simply a contrast between this quantity for $a = 1$ and $a = 0$; $\theta_t^a$ specialises the general $\theta_{t'}$ of Appendix C to this simple static binary-treatment setting.

Define $g_A(a \mid x) = \mathbb{P}(A = a \mid X = x)$ and $g_{C,t}(a, x) = \mathbb{P}(C_t = 1 \mid C_{t-1} = 1, A = a, X = x)$. The function $g_A(a \mid x)$ is the treatment propensity score (the probability of receiving treatment level $A = a$ given covariates $X = x$) and $g_{C,t}(a, x)$ is the probability of remaining uncensored in period $t$ conditional on being uncensored up to period $t - 1$, treatment level $a$ and covariates $x$. Finally, define $q_t(a, x) = \mathrm{E}[Y_t \mid A = a, C_t = 1, X = x]$ as the survival probability conditional on treatment level $a$, remaining uncensored up to period $t$, and covariates $x$. Since we condition on $C_t = 1$, $\tilde{Y}_t$ can be replaced with $Y_t$ in $q_t(a, x)$.

Our causal identifying assumptions lead to two canonical representations for $\theta_t^a$ in terms of the observed data. The first is an IPW representation. Define the weight function

$$
\omega_t^a = \frac{\mathbb{1}\{A = a\}}{g_A(a \mid X)} \prod_{k=1}^{t} \frac{C_k}{g_{C,k}(a, X)},
$$

where the first term is an inverse probability of treatment weight and the second term is a cumulative inverse probability of censoring weight. The censoring weights are cumulative because censoring can occur in any period $t$, whereas the treatment is static and assigned once at baseline. Under the causal identifying assumptions it can be shown that

$$
\theta_t^a = \mathrm{E}\left[\omega_t^a \tilde{Y}_t\right]. \tag{4}
$$

The intuition behind IPW is that the weighting term rebalances the study sample such that in each period the treatment and censoring mechanisms are independent of the baseline covariates $X$. Under the identifying assumptions, contrasts between treated and untreated individuals in the weighted sample consistently estimate the causal estimand in Equation 3. An IPW estimator can be constructed using a sample analogue of the representation in Equation 4,

$$
\begin{aligned}
\hat{\theta}_t^{a,\text{IPW}} &= \frac{1}{n} \sum_{i=1}^{n} \left[ \hat{\omega}_{i,t}^{a} \tilde{Y}_{i,t} \right] \\
&= \frac{1}{n} \sum_{i=1}^{n} \left[ \frac{\mathbb{1}\{A_i = a\}}{\hat{g}_A(a \mid X_i)} \prod_{k=1}^{t} \frac{C_{i,k}}{\hat{g}_{C,k}(a, X_i)} \tilde{Y}_{i,t} \right],
\end{aligned}
$$

where $\hat{g}_A(a \mid x)$ and $\hat{g}_{C,k}(a, x)$ are model predictions for the treatment propensity score and censoring probability.

The second representation is the so-called ‘g-formula’ or outcome-model representation:

$$
\begin{aligned}
\theta_t^a &= \mathrm{E}\left[q_t(a, X)\right] \\
&= \mathrm{E}\left[\mathrm{E}[Y_t \mid A = a, C_t = 1, X]\right].
\end{aligned}
\tag{5}
$$

The intuition behind this approach is that if the censoring mechanism is independent of the outcome conditional on treatment and baseline covariates, then we can obtain consistent estimates of the causal estimand in Equation 3 by estimating the conditional survival probability $q_t(a, x)$ among uncensored individuals before averaging over the covariate distribution. A g-formula estimator can be constructed by replacing the representation in Equation 5 with its sample analogue:

$$
\hat{\theta}_t^{a,\text{g}} = \frac{1}{n} \sum_{i=1}^{n} \hat{q}_t(a, X_i),
$$

where $\hat{q}_t(a, x)$ are predictions from an outcome model.

The IPW and g-formula estimators are examples of ‘plug-in’ estimators – that is, estimators based on a sample analogue of some representation of the estimand of interest with estimates for the unknown population quantities ‘plugged in’. These unknown population quantities are referred to as ‘nuisance parameters’. In IPW methods, the nuisance parameters are the treatment propensity score $g_A(a \mid x)$ and censoring probability $g_{C,k}(a, x)$, whereas in g-formula methods the nuisance parameter is the outcome model $q_t(a, x)$. In practice, these quantities are often estimated via parametric models (e.g. logistic regression). If the parametric models are mis-specified (which is likely for complex treatment or outcome mechanisms) then parametric IPW and g-formula estimators will produce biased estimates of the causal estimand $\theta_t^a$.

One might hope to rectify the situation by employing data-adaptive machine learning methods (e.g. random forests or penalised regression) to learn the nuisance parameters. The greater flexibility inherent to these methods helps to avoid bias due to model mis-specification. However, this flexibility comes at a cost. Machine learning estimators typically employ regularisation techniques to prevent overfitting, leading to regularisation bias in the estimators for the nuisance parameters. This regularisation bias can propagate into large first-order biases in $\hat{\theta}_t^{a,\text{IPW}}$ and $\hat{\theta}_t^{a,\text{g}}$ which vanish more slowly than $n^{-1/2}$ as the sample size grows[14]. These biases are known as ‘plug-in’ biases. The presence of plug-in bias also makes statistical inference challenging – for example, confidence intervals constructed using standard methods may suffer from poor coverage.

To remedy these issues, we construct debiased machine learning estimators based on the estimand’s efficient influence curve (EIC) under the nonparametric model (i.e. the model comprising all possible probability distributions over the observed data). The EIC is a mean-zero function which quantifies the sensitivity of an estimand to small changes in the underlying data-generating process. Importantly, the

EIC characterises the first-order plug-in bias, meaning that it can be used to construct ‘debiased’ estimators which eliminate plug-in bias. The EIC also plays a critical role in semiparametric efficiency theory, as it provides an asymptotic lower variance bound within the large class of regular and asymptotically linear estimators[15,16]. Estimators based on the EIC are efficient, in the sense that their asymptotic variance is no larger than that of any other estimator within the class.

It can be shown that the EIC for $\theta_t^a$ under the nonparametric model is

$$
\begin{aligned}
\varphi_t^a(O) &= q_t(a, X) + \omega_t^a \Big[ Y_t - q_t(a, X) \Big] - \theta_t^a \\
&= \underbrace{q_t(a, X)}_{\text{g-formula}} + \underbrace{\frac{\mathbb{1}\{A = a\}}{g_A(a \mid X)} \prod_{k=1}^{t} \frac{C_k}{g_{C,k}(a, X)}}_{\text{IPW}} \Big[ Y_t - q_t(a, X) \Big] - \theta_t^a.
\end{aligned}
\tag{6}
$$

The EIC involves a sum of three terms: an outcome model (g-formula component), a ‘debiasing’ term involving inverse-probability-weighted residuals from the outcome model, and the estimand $\theta_t^a$ itself. The EIC can be used to construct various debiased estimators. For example, the mean-zero property can be used to construct an ‘estimating equation’ or ‘moment condition’ estimator

$$
\hat{\theta}_t^{a,\text{EE}} = \frac{1}{n} \sum_{i=1}^{n} \left\{ \hat{q}_t(a, X_i) + \frac{\mathbb{1}\{A_i = a\}}{\hat{g}_A(a \mid X_i)} \prod_{k=1}^{t} \frac{C_{i,k}}{\hat{g}_{C,k}(a, X_i)} \Big[ Y_{i,t} - \hat{q}_t(a, X_i) \Big] \right\}.
\tag{7}
$$

Alternatively, since the EIC characterises the plug-in bias, a debiased ‘one-step’ estimator can be constructed by estimating the EIC and subtracting it from an initial plug-in (g-formula) estimator. In the case of $\theta_t^a$ the estimating equation and one-step estimators coincide, but this does not hold in general.

One potential drawback of the estimating equation or one-step estimators is that they can deliver estimates which lie outside the possible range of the estimand. For example, because $\theta_t^a$ is a probability, it must lie in $[0, 1]$. However, the estimator in Equation 7 could in theory produce estimates $\hat{\theta}_t^{a,\text{EE}}$ outside this range. This is because the debiasing step occurs on the scale of the estimand, meaning that the estimators are no longer plug-in estimators (which are guaranteed to respect global model constraints).

An alternative approach to constructing debiased estimators is to perform the debiasing step on the distributional scale. This method is known as targeted minimum loss-based estimation (TMLE)[17]. The basic idea behind TMLE is to construct an initial plug-in (g-formula) estimator, before iteratively fluctuating the plug-in estimator in a ‘targeting’ step involving the inverse probability weights such that the resulting predictions approximately solve the EIC estimating equation. The fluctuation step is carried out in such a way that the outcome model continues to respect global model constraints – i.e. it remains a ‘plug-in’ estimator. TMLE can be thought of as constructing a ‘targeted’ plug-in estimator which is optimised for the estimand of interest.

EIC-based estimators work by eliminating first-order plug-in bias. As a result, the remaining bias in these estimators is often second-order, meaning that it contains either products or squares of errors in the estimators for the nuisance parameters. The second-order nature of the bias means that it is $o_P(n^{-1/2})$ whenever the nuisance estimators converge faster than $n^{-1/4}$. This means that flexible machine learning methods (which generally cannot achieve $n^{-1/2}$-rate convergence but can often converge faster than $n^{-1/4}$) can be used to estimate the nuisance parameters while still retaining valid inference.

In our more complex settings involving continuous treatments, sequential interventions, and competing risks, we use a generalisation of the above framework developed in Díaz *et al.*[5], Díaz *et al.*[11]. In the general case, the weighting function $\omega_t^{\mathbb{d}}$ can be written as a density ratio

$$\omega_t^{\mathbb{d}}(c_t, a_t, h_t) = \frac{g_{A,t}^{\mathbb{d}}(a_t \mid h_t)}{g_{A,t}(a_t \mid h_t)} \frac{c_t \times r_t}{g_{C,t}(a_t, h_t)}, \tag{8}$$

where $g_{A,t}^{\mathbb{d}}(a_t \mid h_t)$ is the p.d.f. of $A_t^{\mathbb{d}}$ conditional on $h_t$, $g_{A,t}(a_t \mid h_t)$ is the p.d.f. of $A_t$ given $C_{t-1} = R_t = 1$ and $h_t$, and $g_{C,t}(a_t, h_t) = \mathbb{P}(C_t = 1 \mid C_{t-1} = R_t = 1, A_t = a_t, H_t = h_t)$, and $r_t$ is the realised value of $R_t$. In the general case with time-varying treatments and covariates, the treatment propensity score, censoring probabilities, and outcome model all condition on the history $h_t$ up to time $t$.

To operationalise our TMLE procedure, we use a Super Learner[18] to build initial predictions for the outcome model $\hat{q}_t(a_t, h_t)$ and density ratio $\hat{\omega}_t^{\mathbb{d}}(c_t, a_t, h_t)$ before debiasing our initial outcome model in a targeting step such that the resulting predictions approximately solve the EIC estimating equation. The density ratio can be estimated directly using a classification trick (see Díaz *et al.*[5], Section 5.4). The Super Learner is an ensemble method which builds a convex combination of predictions from a library of regression algorithms, with weights chosen to minimise cross-validated mean squared prediction error. For both the outcome model and the density ratio we include in our library a generalised linear model, a generalised linear model with elastic-net regularisation[19], and a random forest. We use five-fold cross-fitting: the nuisance functions are estimated on four folds and used to make predictions for the held-out fold.

#### E.1 Adaptation for sequential treatment rules

For our static treatment rules, treatment is intervened upon only at baseline and we implement the estimator above using the `lmtp` R package directly[20]. Our sequential treatment rules intervene at each Census wave, but exposure and time-varying covariates are only measured at these $K = 3$ waves (1991, 2001, 2011), whereas the outcome process is observed on a finer time grid. Applying the estimator above directly to an annual panel constructed by carrying exposure forward from the last observed wave would make the held exposure a deterministic function of history between waves; shifting a deterministic quantity produces a counterfactual value with zero density under the natural law, violating Assumption A1 in every non-Census year.

We avoid this by only estimating a treatment density ratio at the $K$ wave times. Between waves, we treat exposure as a held covariate, $\check{A}_t = A_{\ell(t)}$, where $\ell(t)$ indexes the most recent wave at or before $t$, and extend the history $H_t$ to include $e(t)$, the time elapsed since the last wave. In non-Census years, both the natural and the shifted exposures are defined as this held value, so the corresponding density-ratio factor in $\omega_t^{\mathbb{d}}$ is 1 by construction, and the outcome regression $q_t$ is evaluated as a function of $(H_t, \check{A}_t, e(t))$. Assumption A1 therefore continues to apply at every $t = 1, \ldots, \tau$ under this construction of $A_t$ and $H_t$: the shifted held value $\check{A}_t^{\mathbb{d}}$ must lie within the empirical support of $\check{A}_t$ among individuals sharing the relevant $e(t)$ stratum and history.

### References


1. Smith, J. D. *et al.* PM2.5 on the London Underground. *Environ. Int.* **134,** 105188 (2020).
2. Metcalfe, R. D. & Roth, S. *Making the Invisible Visible: The Impact of Revealing Indoor Air Pollution on Behavior and Welfare* NBER Working Paper 33510 (National Bureau of Economic Research, 2025).
3. Smith, J. D. *et al.* London hybrid exposure model: improving human exposure estimates to NO2 and PM2.5 in an urban setting. *Environ. Sci. Technol.* **50,** 11760–11768 (2016).
4. Diffey, B. L. An overview analysis of the time people spend outdoors. *Br. J. Dermatol.* **164,** 848–854 (2011).
5. Díaz, I., Williams, N., Hoffman, K. L. & Schenck, E. J. Nonparametric causal effects based on longitudinal modified treatment policies. *J. Am. Stat. Assoc.* **118,** 846–857 (2023).
6. Richardson, T. S. & Robins, J. M. *Single world intervention graphs (SWIGs): A unification of the counterfactual and graphical approaches to causality* Working Paper 128 (Center for Statistics and the Social Sciences, University of Washington, 2013).
7. Young, J. G., Hernán, M. A. & Robins, J. M. Identification, estimation and approximation of risk under interventions that depend on the natural value of treatment using observational data. *Epidemiol. Methods* **3,** 1–19 (2014).
8. Pearl, J. *Causality: Models, reasoning, and inference* (Cambridge University Press, 2000).
9. Splawa-Neyman, J. On the application of probability theory to agricultural experiments. Essay on principles. Section 9. Trans. by Dabrowska, D. M. & Speed, T. P. *Stat. Sci.* **5,** 465–472 (1990).
10. Rubin, D. B. Estimating causal effects of treatments in randomized and nonrandomized studies. *J. Educ. Psychol.* **66,** 688–701 (1974).
11. Díaz, I., Hoffman, K. L. & Hejazi, N. S. Causal survival analysis under competing risks using longitudinal modified treatment policies. *Lifetime Data Anal.* **30,** 213–236 (2024).
12. Van Ryswyk, K. *et al.* Impacts of Subway System Modifications on Air Quality in Subway Platforms and Trains. *Environmental Science & Technology* **55,** 11133–11143 (Aug. 2021).
13. Hernán, M. A. & Robins, J. M. *Causal inference: What if* (Chapman & Hall/CRC, 2020).
14. Chernozhukov, V. *et al.* Double/debiased machine learning for treatment and structural parameters. *Econom. J.* **21,** C1–C68 (2018).
15. Bickel, P. J., Klaassen, C. A. J., Ritov, Y. & Wellner, J. A. *Efficient and adaptive estimation for semiparametric models* (Johns Hopkins University Press, 1993).
16. Van der Vaart, A. W. in *Asymptotic Statistics* 358–432 (Cambridge University Press, 1998).
17. van der Laan, M. J. & Rose, S. *Targeted Learning: Causal Inference for Observational and Experimental Data* (Springer, 2011).
18. van der Laan, M. J., Polley, E. C. & Hubbard, A. E. Super Learner. *Stat. Appl. Genet. Mol. Biol.* **6,** Article 25 (2007).
19. Zou, H. & Hastie, T. Regularization and variable selection via the elastic net. *J. R. Stat. Soc. B* **67,** 301–320 (2005).
20. Williams, N. T. & Díaz, I. lmtp: an R package for estimating the causal effects of modified treatment policies. *Obs. Stud.* **9,** 103–122 (2023).
